# Effects of Congestion on Lung Structure in Heart Failure: Insights from quantitative photon-counting computed tomography

**DOI:** 10.64898/2026.12.05.26369756

**Authors:** Dominik Jenca, Svetlana Yarnykh, Barry A Borlaug, Lorina Mihaliova, Zuzana Hauserova, Misuzu Kitamoto, John D Newell, Samuel Peterson, Eric A Hoffman, Theodor Adla, Josef Kautzner, Josef Stehlik, Vojtech Melenovsky

## Abstract

**Background:** Elevated pulmonary capillary pressures cause lung congestion and pulmonary hypertension in heart failure (HF). However, the relationships between congestion and lung structural changes remain understudied.

**Objectives:** The study aimed to compare photon-counting computed tomography (PCCT)–derived measures in heart failure (HF) patients against control subject and to assess their relationships with hemodynamics, pulmonary function and a composite endpoint of all-cause death, urgent heart transplantation, or left ventricular assist device implantation.

**Methods:** We prospectively enrolled adults with HF and non-HF controls. Participants underwent clinical assessment, laboratory and pulmonary function testing, echocardiography, right heart catheterisation, and chest PCCT with subsequent AI analysis.

**Results:** The study included 186 patients with HF (82% men; 88% HFrEF) and 43 controls. Lung density (LD), ground glass opacities (GGO), reticulation, and high attenuation areas (HAA) were increased in HF and correlated with pulmonary artery wedge pressure (PAWP). Over a median follow-up of 193 days, multivariable Cox regression analysis adjusted for age, sex, left ventricular ejection fraction, log-transformed NT-proBNP and HF aetiology demonstrated that LD (adjusted hazard ratio [aHR], 1.33 per 1-SD; 95% CI, 1.04–1.69; p = 0.019) and GGO (aHR, 1.28 per 1-SD; 95% CI, 1.03–1.55; p = 0.015) were each associated with the composite endpoint. In contrast, PAWP (aHR, 1.04 per 1-SD; 95% CI, 0.84–1.30; p = 0.69) and HAA (aHR, 1.23 per 1-SD; 95% CI, 0.96–1.53; p = 0.081) were not associated with the outcome.

**Conclusions:** Quantitative PCCT reveals increased LD and interstitial abnormalities in HF, which are correlated with hemodynamic congestion and associated with the composite endpoint.

**Trial registration number:** NCT06331208

**Graphical abstract Key study results:** Patients with heart failure have increased lung tissue volume, mean lung density and ground glass opacities, high attenuation areas and reticulation. The forest plot shows the adjusted associations between lung density, ground glass opacities and pulmonary artery wedge pressure and the composite endpoint of all-cause death, urgent HTx and LVAD implantation.

Abbreviations: CI: confidence interval; GGO: ground glass opacities; HAA: high attenuation areas; HF: heart failure; HTx: heart transplantation; LVAD: left ventricular assist device; PAWP: pulmonary artery wedge pressure

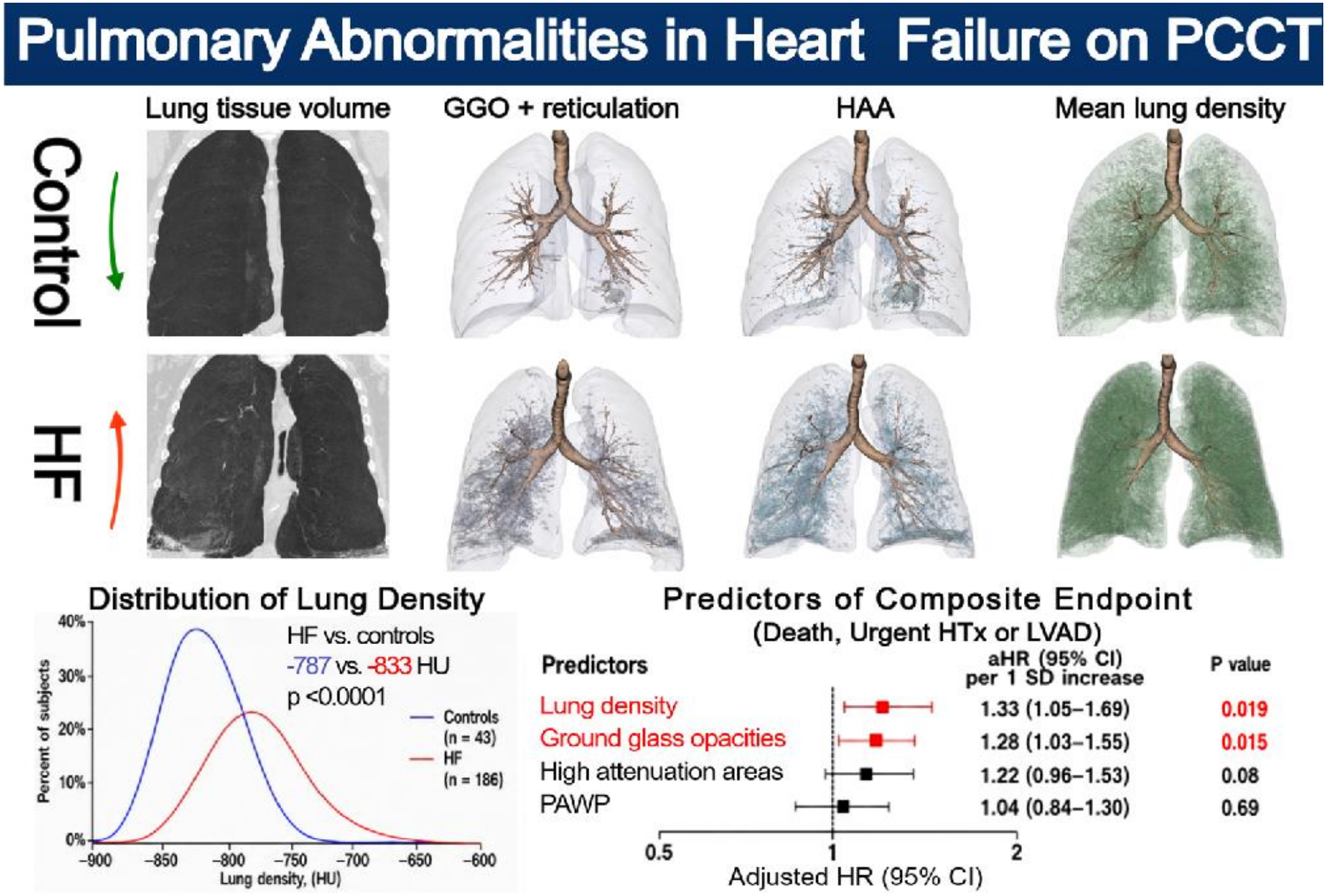

## 1. Introduction

Heart-lung interactions are central to the pathophysiology of heart failure (HF),^1^ as elevation in pulmonary capillary pressure causes lung congestion, resulting in impaired gas exchange, increased work of breathing, and symptoms of dyspnoea. Chronic lung congestion also increases resistance and stiffness of pulmonary vasculature, contributing to the development of pulmonary hypertension (PH)^2–5^ which may lead to right-sided HF and further increased risk of adverse outcomes.^6–8^ Congestion is accordingly a key therapeutic target in HF, as pulmonary decongestion improves symptoms, hemodynamics and prognosis in HF.^9–12^

However, the determinants of congestion are still incompletely understood - there may be factors beyond elevated pulmonary capillary pressure that affect the balance of interstitial fluid in the lung parenchyma.^3,13,14^ It may be important to distinguish between intravascular and interstitial lung congestion. While they are interrelated, interstitial congestion may be associated with more persistent symptoms and worse outcomes.^15^

Chest computed tomography (CT) is a widely used imaging modality capable of quantifying pulmonary structure and characteristics of intravascular and interstitial tissues.^16–18^ AI-based image algorithms may help to quantitatively analyse lung structures in 3D without the need for contrast administration.^17,19–21^ Recent advances in photon-counting CT (PCCT) technology have further enhanced spatial resolution, reduced scan time, and lowered radiation exposure.^22^ These developments make quantitative PCCT a promising tool for detecting congestion features in patients with known or possible HF. However, the relationships of PCCT-derived measures with hemodynamics, pulmonary function, symptoms, and clinical outcomes remain incompletely characterized in patients with HF. The aim of the present study was to use PCCT to compare lung structure in patients with HF against control subjects and to investigate associations of PCCT-derived parameters with hemodynamic congestion, pulmonary function, symptom severity and clinical outcomes.

## 2. Methods

This observational study was approved by the local ethics committee; it complies with the Declaration of Helsinki and Good Clinical Practice guidelines. The study was registered at ClinicalTrials.gov (NCT06331208, LUNG HF project).

### Study population

The study prospectively enrolled patients with HF referred for evaluation of HF interventions (left ventricular assist devices or heart transplant, mitral or tricuspid transcatheter edge-to-edge repair) and control subjects without HF. The control group consisted of healthy volunteers and non-HF patients undergoing a medically indicated invasive procedure, typically a closure of persistent foramen ovale. All patients were at least 18 years old and signed informed consent.

Both groups underwent extensive lung phenotyping, including right heart catheterisation (healthy volunteers were not catheterized) and pulmonary function testing (PFT). Patients with active cancer, systemic infection, uncontrolled endocrine disease, acute coronary syndrome, significant lung disease (chronic obstructive pulmonary disease [COPD] > stage 2 or moderate to severe interstitial lung disease) or failure of other organ (end-stage kidney disease, liver failure or cirrhosis) were excluded.

### Blood biochemistry

In the morning on the day of right heart catheterisation (RHC), blood and urine samples were obtained in fasting state between 6 and 7 AM. Biochemistry laboratories (including markers of inflammation and iron metabolism) were analysed by the Abbott Architect ci1600 analyser to explore potential contribution to pulmonary abnormalities. Circulating interleukin-6 (IL-6) was verified by Elecsys IL6 method (ECLIA by Roche Diagnostics, Mannheim, Germany).

### Pulmonary function tests

Spirometry and diffusing capacity for carbon monoxide (DLCO) testing were assessed by EasyOnePro (NDD Medizintechnik, Zurich, Switzerland) according to established guidelines ^23,24^. Airflow obstruction on spirometry was defined as a forced expiratory volume in one second (FEV_1_) <80% and FEV_1_/FVC (forced vital capacity) ratio <70%. Restrictive ventilatory pattern was defined as total lung capacity (TLC) lower than 80% of predicted values.^25^ Mixed ventilatory pattern was a combination of obstruction and restriction. DLCO was adjusted for haemoglobin concentration. The detailed protocol is described in **Supplement 1**.

### Cardiac structure, function, and HF symptom evaluation

Patients underwent detailed comprehensive transthoracic echocardiographic examination including 2D, M mode, tissue and colour doppler according to guidelines^26^ using Vivid 9 or Vivid E95 (GE HealthCare, Chicago, Illinois). Symptom severity was quantified by Kansas City Cardiomyopathy questionnaire (KCCQ).^27^

### Hemodynamic assessment

RHC was executed in supine position in the fasted state through right jugular vein or femoral vein. A balloon-tipped Swan-Ganz catheter was used for measurements of right atrial (RA), right ventricular (RV), pulmonary artery (PA) and pulmonary artery wedge pressure (PAWP) with fluoroscopic guidance, according to the guidelines^28^ and using mid-thoracic zero pressure level. Pressure waveforms were recorded over several respiratory cycles and analysed by an invasive hemodynamic module (Mac-Lab, GE Healthcare), which provided automated waveform annotation and pressure measurements. Blood samples for analysis were drawn from PA and wedged position. Proper wedging was defined by oxygen saturation >95 %.^29^ Cardiac output (CO) was calculated by thermodilution technique, averaging triplicate measurements with variation <10%. Transpulmonary pressure gradient (TPG) was calculated by subtraction of PAWP from mean PA pressure and pulmonary vascular resistance (PVR) in Wood units as TPG/CO.

### Chest CT

Participants underwent high resolution PCCT using the Naeotom Alpha scanner (Siemens Healthineers, Erlangen, Germany). CT was performed on the same day as RHC in majority of patients (mean date difference was 0 ± 1 day). Scans were performed in full inspiration and full expiration. The CT scanning protocol is described in detail in **Supplement 1 and Supplementary tables 1, 2.** Quantitative analysis of PCCT data was performed in blinded fashion at VIDA Diagnostics (VIDALUNG.AI, Coralville, Iowa, USA). This automated AI-based analytic platform uses proprietary AI-driven algorithms to quantify lung volumes, densities, vessel volumes, and tissue texture. Lung density (LD) was quantified in Hounsfield units (HU), which represent tissue attenuation on CT scans. By convention, water has a value of 0 HU and air –1000 HU. High attenuation areas (HAA) were defined as lung voxels within the range of -700 HU to - 250 HU and low attenuation areas (LAA) as lung voxels at or below -950 HU. Density change was evaluated per voxel based on the disease probability measure (DPM) to distinguish functional small airway disease-related air trapping from emphysema.^21^

### Clinical Events

Patients were prospectively followed from the time of RHC (day 0) for occurrence of the composite endpoint of all-cause death, urgent heart transplantation (HTx), or implantation of left ventricular assist device (LVAD), as previously described.^30^

### Statistical analysis

Continuous data are presented as means and standard deviations or medians and interquartile ranges, as appropriate. Nominal data are shown as frequency counts and percentages. Between-group differences were tested by using the χ^2^ test for categorical variables, and Student t test or Mann-Whitney U test for continuous variables. Comparisons between groups in continuous variables were assessed using ANCOVA, with study group as a fixed effect and age as a covariate. Categorical variables were compared using logistic regression with age adjustment. Pearson’s correlation was used to assess linear association between continuous variables. Variables with p<0.10 in univariable analysis and clinically relevant covariates were entered into multivariable regression analysis. Backward elimination was subsequently performed. Prognostic analyses were restricted to patients with HF. Kaplan-Meier survival analysis was used to assess event-free survival of patients with Gehan-Breslow-Wilcoxon test comparison between groups. We used multivariable Cox proportional hazards analysis to assess the association of PCCT-derived lung parameters and predictors with composite endpoint. All statistical tests and confidence intervals were two-sided with p<0.05 considered as statistically significant. Statistical analyses were conducted with JMP 18 and 19.

### Data availability statement

The data that support the findings of this study are available from the corresponding author (VM) upon reasonable request.

## 3. Results

### 3.1 Study population and pulmonary function

A total of 186 patients with chronic HF (mean age 59 years, 82% men, 93% NYHA II-III) and 43 control subjects were enrolled in this prospective study (**Table 1**). Controls had similar body size and sex distribution, but were 6.2 years younger than HF group, so all subsequent group comparisons are age adjusted. The vast majority (88%) of patients had HF with reduced ejection fraction (HFrEF), and RV dysfunction was present in 73% of the HF group.

**Table 1.** Baseline characteristics of examined subjects.

| **Variable** | **Controls<br>n=43** | **Heart failure<br>n=186** | **age-adjusted p** |
|---|---|---|---|
| Age, y | 52.7 ± 9.3 | 58.9 ± 11.0 | - |
| Male sex, % | 31 (72) | 153 (82) | 0.08 |
| Height, cm | 177 ± 8.3 | 176 ± 9.3 | 0.84 |
| Weight, kg | 88.7 ± 17.7 | 88.1 ± 18.1 | 0.88 |
| BMI, kg.m<sup>-2</sup> | 28.2 ± 4.9 | 28.4 ± 5.0 | 0.88 |
| NYHA grade I/II/III/IV, %* | NA | 2/27/67/5 | N/A |
| NT-proBNP, pg.mL<sup>-1</sup> (median, IQR) | 38 (19-73) | 2924 (1471-5752) | <0.0001 |
| KCCQ total symptom score | 95 ± 8 | 61 ± 25 | <0.0001 |
| KCCQ overall summary score | 94 ± 10 | 51 ± 23 | <0.0001 |
| HF etiology (DCM, CAD), % | - | 60 / 40 | N/A |
| HFrEF, HFpEF, % | - | 88 / 12 | N/A |
| HF duration, y (median, IQR) | - | 6.4 (2.3-11.6) | N/A |
| History of hypertension, % | 32 | 41 | 0.60 |
| History of diabetes, % | 12 | 33 | 0.026 |
| History of COPD/asthma, % | 0 | 16 | 0.0008 |
| History of pulmonary embolism, % | 0 | 4 | 0.08 |
| eGFR, CKD-EPI, ml.min<sup>-1</sup>.1.73m<sup>-2</sup> | 86.8 ± 12.0 | 63.0 ± 22.1 | <0.0001 |
| Systolic blood pressure, sitting, mmHg | 127 ± 16 | 106 ± 17 | <0.0001 |
| Diastolic blood pressure, sitting, mmHg | 82 ± 9 | 71± 11 | <0.0001 |
| Heart rate, sitting, bpm<sup>-1</sup> | 68 ± 13 | 77 ± 13 | <0.0001 |
| % of patients receiving BB/RASi/MRA/SGLT2i** | 5/29/0/0 | 83/74/87/85 | N/A |
| Furosemide daily dose, mg | - | 94 (40-160) | N/A |
| **Right heart catheterisation\*\*\*** |  |  |  |
| RAP, mmHg | 5.1 ± 3.7 | 9.3 ± 5.4 | 0.022 |
| Mean PA pressure, mmHg | 15.7 ± 4.5 | 33.3 ± 12.0 | <0.0001 |
| PAWP, mmHg | 8.4 ± 4.1 | 21.0 ± 8.6 | <0.0001 |
| Pulmonary vascular resistance, W.u. | 1.17 ± 0.33 | 3.38 ± 2.25 | 0.0009 |
| Cardiac output, L.min<sup>-1</sup> | 6.5 ± 2.6 | 3.9 ± 1.0 | <0.0001 |
| **Echocardiography** |  |  |  |
| Left ventricle end-diastolic diameter, mm | 50 ± 4.1 | 69 ± 12 | <0.0001 |
| Left ventricular EF, % | 63 ± 2.8 | 26 ± 13 | <0.0001 |
| Left atrial volume index, ml.m<sup>-2</sup> | 30 ± 10 | 60 ± 25 | <0.0001 |
| RV dysfunction grade, 0-4 | 0 ± 0 | 2.1 ± 1.3 | <0.0001 |
| RVD 1, mm | 37 ± 4.1 | 45 ± 7.2 | <0.0001 |
| Mitral regurgitation grade, 0-4 | 0.72 ± 0.50 | 2.43 ± 1.28 | <0.0001 |
| Tricuspid regurgitation grade, 0-4 | 0.95 ± 0.38 | 2.11 ± 1.01 | <0.0001 |
| **Pulmonary function tests** |  |  |  |
| FVC, L | 4.6 ± 0.8 | 3.4 ± 1.0 | <0.0001 |
| FEV<sub>1</sub>, L | 3.6 ± 0.7 | 2.5 ± 0.8 | <0.0001 |
| FEV<sub>1</sub>/FVC | 0.78 ± 0.07 | 0.73 ± 0.08 | 0.002 |
| DLCO adjusted for haemoglobin, ml.min<sup>-1</sup>.mmHg<sup>-1</sup> | 29 ± 6.1 | 20 ± 6.3 | <0.0001 |
| KCO, ml.min<sup>-1</sup>.mmHg<sup>-1</sup>.L<sup>-1</sup> | 5.0 ± 1.2 | 4.1 ± 1.0 | <0.0001 |
| Total lung capacity, L | 6.1 ± 1.1 | 5.2 ± 1.1 | 0.007 |

\* Percentages are not total 100 because of rounding \*\* RASi: ACEi or ARB or ARNi; \*\*\*Invasive hemodynamics available from 16 controls subjects .BB: betablocker; BMI: Body mass index; ; CAD: coronary artery disease; COPD: chronic obstructive pulmonary disease; DCM: dilated cardiomyopathy; DLCO: diffusing capacity for carbon monoxide; eGFR CKD-EPI: estimated glomerular filtration, chronic kidney disease epidemiology collaboration; FEV<sub>1</sub> forced expiratory volume in 1 second; FVC: forced vital capacity; HF: Heart failure; HFrEF: heart failure with reduced ejection fraction; HFmrEF: heart failure with mildly reduced ejection fraction; HFpEF: heart failure with preserved ejection fraction; KCCQ: Kansas City Cardiomyopathy Questionnaire; KCO: carbon monoxide transfer coefficient; MRA: mineralocorticoid receptor antagonist; NYHA: New York Heart Association; PAWP: pulmonary artery wedge pressure; RAS: renin-angiotensin system; RAP right atrial pressure; RV right ventricle; RVD: right ventricular diameter; SGLT2i: sodium-glucose cotransport 2 inhibitor.

Patients with HF had low cardiac output, increased left atrial pressure (reflected by PAWP), and very high prevalence of PH (mean PA pressure >20 mmHg) in 84%. Right atrial pressure was <10 mmHg in 64% of HF patients, indicating that the majority of subjects were examined with normal right-sided filling pressures. Most HF patients were on stable guideline-directed medical therapy for HF, including SGLT2 inhibitors (in 85%). The prevalence of severe comorbidities in HF was relatively low (diabetes mellitus 33%, chronic kidney disease [CKD] 3b-4: 17%, COPD and asthma: 16%). Sensitivity analysis excluding HF patients with COPD and asthma yielded similar results (**Supplementary table 3**). Pulmonary function testing demonstrated reductions in FVC, FEV_1_, DLCO and TLC in HF compared to controls (**Table 1**). 31% of HF patients had obstructive ventilatory pattern, compared to only 13 % of controls, and restriction was present in 18% of HF patients vs. 5% of control group. 15% of patients with HF and 3% of controls had mixed ventilatory defect.

### 3.2 Quantitative PCCT differences between patients with HF and controls

There were no significant difference in quantitative lung structural parameters between patients with HF with preserved ejection fraction ([HFpEF], left ventricular EF ≥50%) and HFrEF^31^ (left ventricular EF <50%) (**Supplementary table 4**), so both phenotypes were analysed together.

On inspiratory CT imaging, there were no differences between HF and control group in total lung volume, but air volume was decreased and tissue volume was increased in HF compared with controls (**Table 2**). Mean LD was increased in HF, with increased heterogeneity and reduced skewness and kurtosis compared to controls. From several pre-specified cut-offs of LD on inspiratory CT scans, the largest difference between HF and controls was in LD below – 856 HU (**Table 2**).

**Table 2.** Quantitative PCCT of lung parenchyma (sum of both lungs)

| **Variable** | **Controls<br>n=43** | **Heart failure<br>n=186** | **age-adjusted p** |
|---|---|---|---|
| **Parameters derived from inspiratory scan** |  |  |  |
| Total inspiratory lung volume, ml | 5633 ± 1050 | 5292 ± 1263 | 0.27 |
| Lung tissue volume, ml | 864 (792-974) | 1019 (868-1199) | <0.0001 |
| Lung air volume, ml | 4762 ± 969 | 4242 ± 1144 | 0.03 |
| Mean lung density, HU | -833 (-855 to -820) | -787 (-818 to -758) | <0.0001 |
| Lung density skewness | 3.49 ± 0.36 | 2.96 ± 0.54 | <0.0001 |
| Lung density kurtosis | 14 (12-16.0) | 10 (8-13) | 0.004 |
| Density < -910 HU, % of lungs | 21 (13-38) | 6.90 (3.21-14.45) | <0.0001 |
| Density < -856 HU, % of lungs | 65 (59-77) | 38 (23-56) | <0.0001 |
| Density < -250 HU, % of lungs | 98 (97.6-98.1) | 97 (96-98) | <0.0001 |
| HU-value 15.<sup>th</sup> percentile | - 917 (-932 to -907) | -893 (-909 to -870) | <0.0001 |
| **Parameters derived from inspiratory and expiratory scan** |  |  |  |
| Total expiratory lung volume, ml | 3187 ± 956 | 3366 ± 823 | 0.28 |
| Expiratory-to-inspiratory volume ratio | 0.57 ± 0.13 | 0.65 ± 0.13 | 0.006 |
| Air trapping expiratory lung volume by DPM, % | 19 (12-40) | 26 (20-40) | 0.46 |
| Emphysema expiratory lung volume by DPM, % | 1.61 (0.45-5.16) | 0.88 (0.21-1.91) | 0.003 |
| Mean lung tissue Jacobian determinant | 1.79 ± 0.37 | 1.56 ± 0.27 | 0.0003 |
| Anisotropic deformation index | 0. 38 ± 0.13 | 0.33 ± 0.11 | 0.009 |
| **Lung interstitial abnormalities** |  |  |  |
| Ground glass opacities, g | 9.1 (3.3-21) | 49 (19-112) | <0.0001 |
| Reticulation, g | 8.4 (4.9-18) | 42 (20-73) | <0.0001 |
| Consolidations, g | 0.2 (0.05-0.5) | 0.5 (0.17-1.9) | 0.36 |
| High attenuation areas, g | 192 (174-221) | 260 (210-349) | <0.0001 |
| Low attenuation areas, g | 4.3 (1.9- 11) | 1.3 (0.5-4.1) | <0.0001 |

DPM: Disease probability measure; HU: Hounsfield units; PCCT: photon-counting computed tomography

Patients with HF demonstrated increased amount of ground glass opacities (GGO), HAA, and reticulation on inspiratory CT scans, along with smaller difference in consolidation and low attenuation areas (**Figure 1**), without difference in honeycombing. Similar results were observed after excluding patients with a history of COPD and asthma (**Supplementary table 5**). Discrimination between HF and controls was good, with area under ROC curve for LD, GGO and HAA ranging from 0.80 to 0.83 (**Supplementary figure 1**). In an exploratory analysis, LD was correlated significantly to GGO, HAA and reticulation (**Supplementary figure 2**). Mean LD and lung texture abnormalities were each correlated with hemodynamic congestion, inflammatory and iron deficiency parameters (**Figure 2 and 3**). The strongest association was between LD and PAWP.

**Figure 1.**
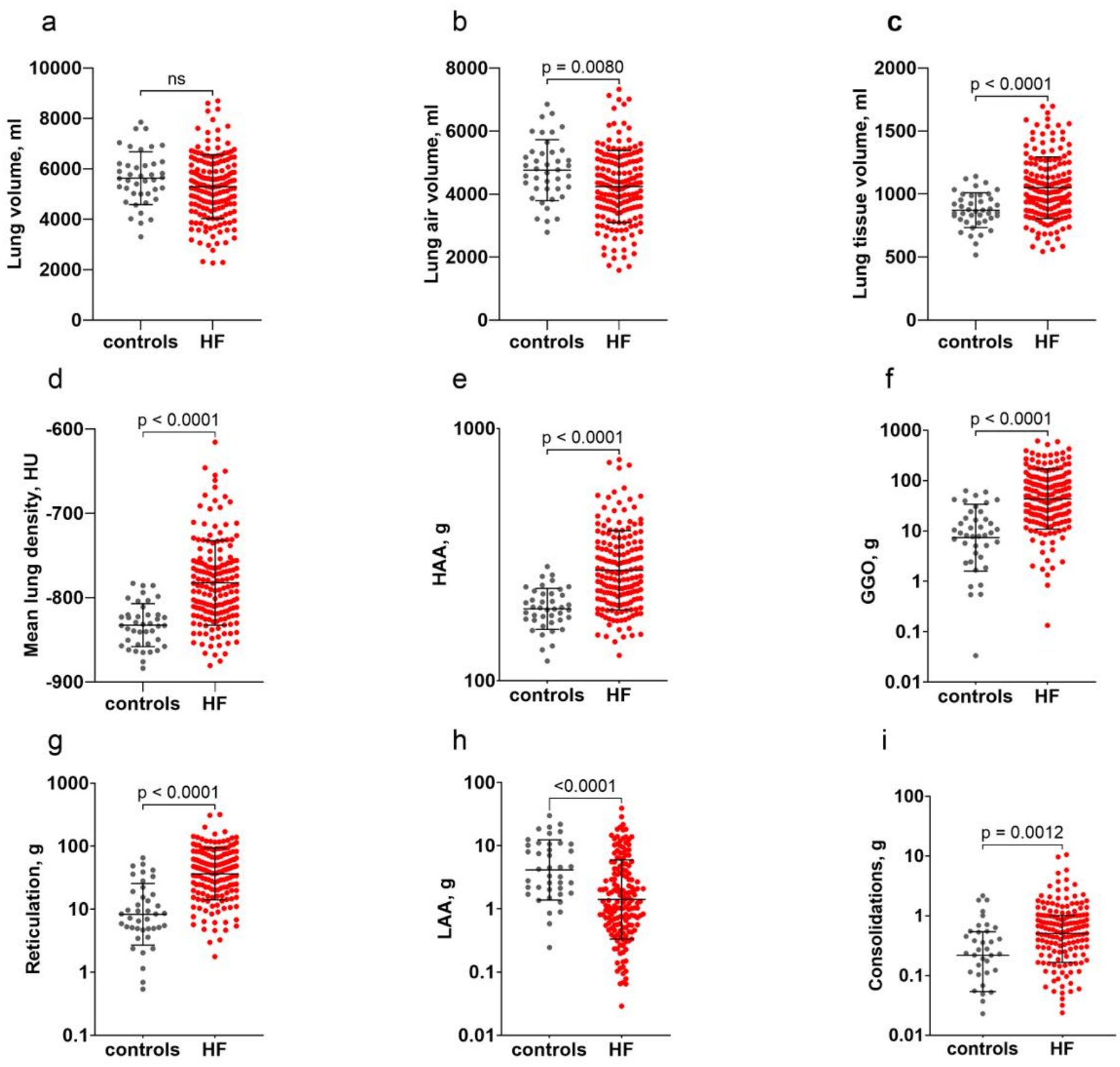
Lung Density and Texture in Controls vs. Patients with HF on Inspiratory PCCT. Comparison of (a) total lung volume, (b) lung air volume, (c) lung tissue volume, (d) mean lung density, (e) high attenuation areas, (f) ground glass opacities, (g) reticulation, (h) low attenuation areas and (i) consolidations between controls and patients with heart failure

**Figure 2.**
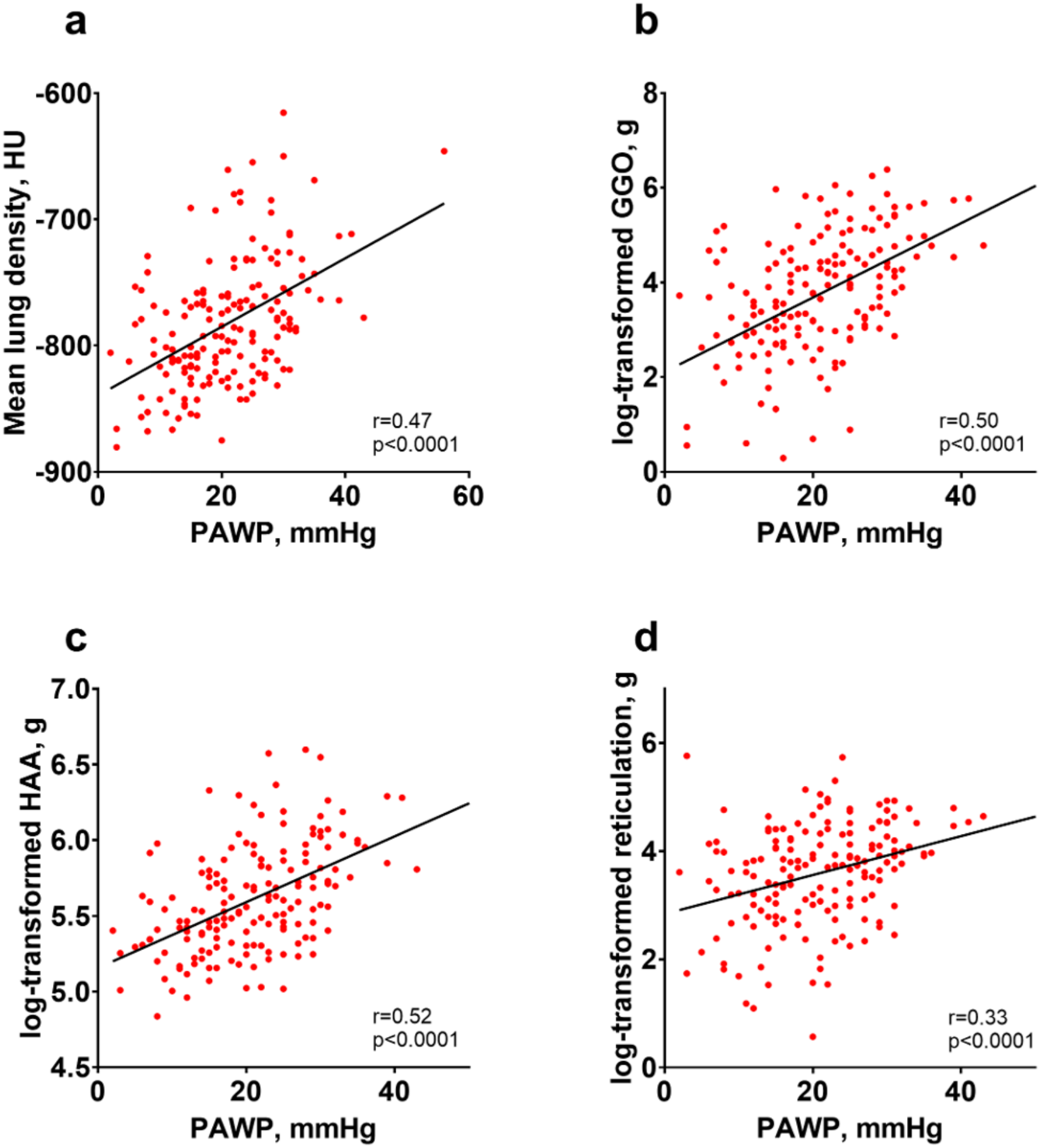
Associations of Lung Density and Lung Texture on Inspiratory PCCT with PAWP in HF patients. Correlations between (a) mean lung density, (b) log-transformed GGO, (c) log-transformed HAA, (d) log-transformed reticulation and PAWP Abbreviations: GGO: ground glass opacity; HAA: high attenuation areas; PCCT: photon-counting computed tomography; PAWP: pulmonary artery wedge pressure

**Figure 3.**
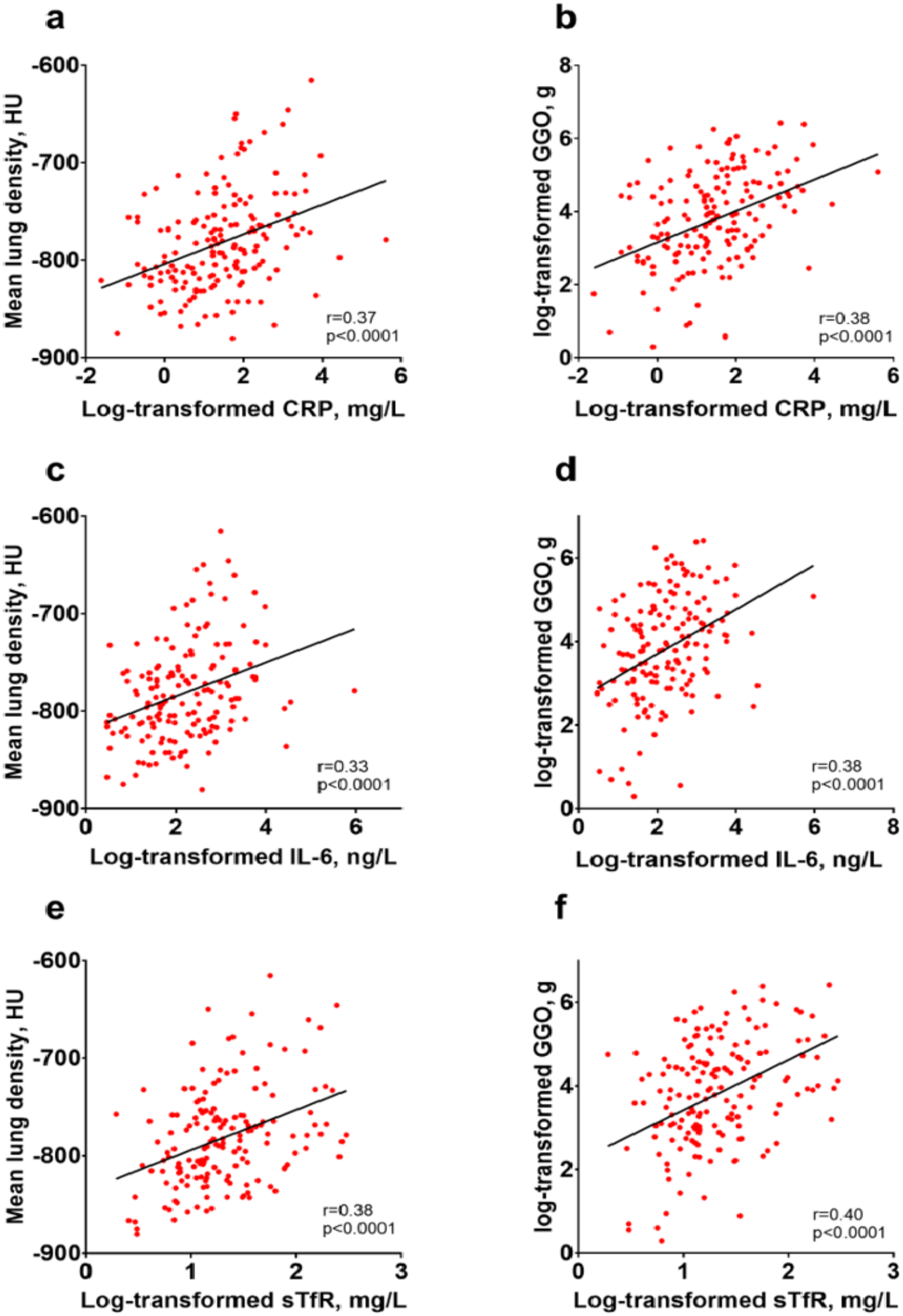
Associations of Lung Density and Lung Texture on Inspiratory PCCT with Inflammatory Markers and sTfR in HF patients. Correlations between Mean Lung Density, Log-transformed GGO and Log-transformed CRP, IL-6 and sTfR Abbreviations: CRP: C-reactive protein; GGO: ground-glass opacity; IL-6: Interleukin 6; PCCT: photon-counting computed tomography; sTfR: soluble transferrin receptor

### 3.3 Determinants of lung congestion in HF patients

In analysis restricted to patients with HF, PAWP explained only 22% of density variance, which may suggest that other nonhemodynamic factors affect lung congestion in HF. LD was associated not only with hemodynamic factors, but also with markers of systemic inflammation (C-reactive protein [CRP], interleukin 6 [IL-6], neutrophil to lymphocyte ratio) and iron deficiency (serum iron, transferrin saturation, soluble transferrin receptor [sTfR], but not with ferritin). Additional associations were observed with markers of hepatic and kidney dysfunction, pharmacotherapy and ischemic aetiology of HF.

In multivariable analysis, PAWP, ischemic aetiology of HF, soluble transferrin receptor, log-transformed CRP and neutrophil to lymphocyte ratio emerged as independent predictors of mean LD (**Table 3**). Similar predictors were identified for GGO and HAA, with both additionally associated with left atrial volume index and HAA with cardiac output (**Table 4** and **Supplementary table 6**).

**Table 3.** Predictors of mean lung CT density in HF patients. Univariable and Multivariable Linear Regression Analysis per 1 SD change of continuous variables

|  | **Univariable model** |  |  |  | **Multivariable model (r<sup>2</sup> adjusted 0.41, RMSE 39.1 p<0.0001)** |  |  |
| **Parameter** | **beta** | **95% CI** | **r<sup>2</sup>** | **p** | **beta** | **95% CI** | **p** |
|---|---|---|---|---|---|---|---|
| PAWP, mmHg | 24.49 | 17.49-31.53 | 0.22 | <0.0001 | **21.32** | **14.74-27.90** | **<0.001** |
| RAP, mmHg | 19.90 | 12.95-26.86 | 0.16 | <0.0001 | - |  |  |
| Cardiac output, L.min<sup>-1</sup> | -0.22 | -7.84-7.40 | <0.0001 | 0.95 |  |  |  |
| Heart rate (from ECG), bpm | 10.80 | 3.12-18.49 | 0.05 | 0.006 | - |  |  |
| LV EF, % | 1.63 | -6.00-9.26 | 0.001 | 0.67 |  |  |  |
| Mitral regurgitation grade (0-4) | 7.63 | -0.32-15.58 | 0.02 | 0.06 | - |  |  |
| Left atrial volume index, ml.m<sup>-2</sup> | 7.81 | 0.24-15.38 | 0.02 | 0.04 | 5.74 | -0.81-12.28 | 0.09 |
| Age, years | 4.40 | -3.52-12.32 | 0.007 | 0.27 | - |  |  |
| Sex (female=1) | -6.33 | -14.83-27.49 | 0.002 | 0.56 |  |  |  |
| BMI, kg.m<sup>-2</sup> | 6.77 | -0.76-14.30 | 0.02 | 0.08 | - |  |  |
| COPD or asthma (any=1) | -2.94 | -23.87-17.99 | 0.0004 | 0.78 |  |  |  |
| Diabetes (yes=1) | 13.01 | -3.05-29.07 | 0.02 | 0.11 | - |  |  |
| HF etiology (ischemic etiology=1) | 22.34 | 6.83-37.86 | 0.05 | 0.005 | **7.10** | **0.49-13.71** | **0.04** |
| Betablockers (any=1) | -37.89 | -57.43 to -18.34 | 0.08 | 0.0002 | - |  |  |
| RAS inhibitors (any=1) | -19.06 | -36.49 to -1.61 | 0.03 | 0.03 | - |  |  |
| SGLT2i (any=1) | -9.96 | -31.21-11.30 | 0.005 | 0.36 |  |  |  |
| TSAT, % | -18.47 | -25.73 to -11.20 | 0.14 | <0.0001 | - |  |  |
| Soluble transferrin receptor, mg.L<sup>-1</sup> | 16.49 | 9.46-23.53 | 0.12 | <0.0001 | **7.41** | **0.76-14.06** | **0.03** |
| Log-transformed CRP, mg.L<sup>-1</sup> | 18.55 | 11.26-25.85 | 0.13 | <0.0001 | **8.36** | **1.33-15.38** | **0.02** |
| Log-transformed NT-proBNP, pg.mL<sup>-1</sup> | 13.67 | 6.41-20.94 | 0.08 | 0.0003 | - |  |  |
| Albumin, g.L<sup>-1</sup> | -8.45 | -15.89 to -1.01 | 0.03 | 0.03 | - |  |  |
| MELD-XI score | 10.26 | 2.86-17.66 | 0.04 | 0.007 | - |  |  |
| eGFR CKD-EPI, ml.min<sup>-1</sup>.1.73 m<sup>-2</sup> | -7.33 | -14.86-0.20 | 0.02 | 0.056 | - |  |  |
| Haemoglobin, g.L<sup>-1</sup> | -12.10 | -19.50 to -4.69 | 0.06 | 0.002 | -5.50 | -11.87-0.87 | 0.09 |
| Neutrophil to lymphocyte ratio (NLR) | 10.67 | 3.30-18.03 | 0.05 | 0.005 | **7.62** | **1.11-14.13** | **0.02** |

BMI: body mass index; COPD: chronic obstructive pulmonary disease; CRP: C-reactive protein; ECG: electrocardiogram; eGFR CKD-EPI: estimated glomerular filtration, chronic kidney disease epidemiology collaboration ; HF: heart failure; LV EF: left ventricular ejection fraction; MELD-XI: model for end-stage liver disease excluding international normalized ratio; PAWP: pulmonary artery wedge pressure; RAP: right atrial pressure; RAS: renin-angiotensin system; SGLT2i: sodium-glucose cotransporter 2 inhibitor; TSAT: transferrin saturation.

**Table 4.** Predictors of log-transformed GGO mass in HF patients. Univariable and Multivariable Linear Regression Analysis per 1 SD change of variables

|  | **Univariate** |  |  |  | **Multivariable model (r<sup>2</sup> adjusted 0.50, RMSE 1.00, p<0.0001)** |  |  |
| **Parameter** | **beta** | **95% CI** | **r<sup>2</sup>** | **p** | **beta** | **95% CI** | **p** |
|---|---|---|---|---|---|---|---|
| PAWP, mmHg | 0.71 | 0.52-0.90 | 0.25 | <0.0001 | **0.56** | **0.38-0.74** | **<0.0001** |
| RAP, mmHg | 0.59 | 0.41-0.78 | 0.19 | <0.0001 | - |  |  |
| Cardiac output, L.min<sup>-1</sup> | 0.07 | -0.14-0.28 | 0.003 | 0.51 |  |  |  |
| Heart rate from ECG, bpm | 0.23 | 0.02-0.44 | 0.03 | 0.03 | - |  |  |
| LV EF, % | 0.03 | -0.18-0.24 | 0.0004 | 0.79 |  |  |  |
| Mitral regurgitation grade (0-4) | 0.19 | -0.03-0.40 | 0.02 | 0.10 | - |  |  |
| Left atrial volume index, ml.m<sup>-2</sup> | 0.21 | 0.003-0.42 | 0.02 | 0.047 | **0.20** | **0.03-0.38** | **0.02** |
| Age, years | 0.16 | -0.06-0.38 | 0.01 | 0.15 | - |  |  |
| Sex (female=1) | -0.19 | -0.77-0.39 | 0.003 | 0.51 | - |  |  |
| BMI, kg.m<sup>-2</sup> | 0.27 | 0.06-0.47 | 0.04 | 0.01 | - |  |  |
| COPD or asthma (any=1) | -0.09 | -0.66-0.48 | 0.0006 | 0.75 |  |  |  |
| Diabetes (yes=1) | 0.33 | -0.11-0.78 | 0.01 | 0.14 | - |  |  |
| HF aetiology (ischemic=1) | 0.67 | 0.24-1.10 | 0.06 | 0.002 | **0.18** | **0.01-0.36** | **0.04** |
| Betablockers (any=1) | -0.92 | -1.46 to -0.38 | 0.06 | 0.001 | **-** |  |  |
| RAS inhibitors (any=1) | -0.50 | -0.98 to -0.02 | 0.03 | 0.04 | - |  |  |
| SGLT2i (any=1) | -0.09 | -0.67-0.49 | 0.0006 | 0.75 |  |  |  |
| TSAT, % | -0.55 | -0.75 to -0.36 | 0.17 | <0.0001 | - |  |  |
| Soluble transferrin receptor, mg.L<sup>-1</sup> | 0.45 | 0.26-0.64 | 0.12 | <0.0001 | **0.40** | **0.16-0.64** | **0.03** |
| Log CRP, mg.L<sup>-1</sup> | 0.53 | 0.33-0.72 | 0.14 | <0.0001 | **0.27** | **0.08-0.45** | **0.01** |
| Log NT-proBNP, ng.L<sup>-1</sup> | 0.39 | 0.19-0.59 | 0.08 | 0.0002 | - |  |  |
| Albumin, g.L<sup>-1</sup> | -0.25 | -0.45 to -0.05 | 0.04 | 0.02 | - |  |  |
| MELD-XI score | 0.35 | 0.14-0.55 | 0.07 | 0.0009 | - |  |  |
| eGFR CKD EPI, ml.min<sup>-1</sup>.1.73 m<sup>-2</sup> | -0.26 | -0.47 to -0.06 | 0.04 | 0.01 | - |  |  |
| Haemoglobin, g.L<sup>-1</sup> | -0.23 | -0.43 to -0.02 | 0.03 | 0.03 | - |  |  |
| Neutrophil to lymphocyte ratio | 0.36 | 0.16-0.56 | 0.07 | 0.0005 | **0.34** | **0.18-0.51** | **0.0004** |

BMI: body mass index; COPD: chronic obstructive pulmonary disease; CRP: C-reactive protein; eGFr> estimated glomerular filtration; HF: heart failure; LV EF: left ventricular ejection fraction; MELD-XI: model for end-stage liver disease excluding international normalized ratio; PAWP: pulmonary artery wedge pressure; RAP: right atrial pressure; RAS: renin-angiotensin system; SGLT2i: sodium-glucose cotransporter 2 inhibitor; TSAT: transferrin saturation.

### 3.4 Functional consequences of pulmonary abnormalities in HF patients

Increased LD and GGO were inversely correlated with % predicted FVC, FEV_1_, DLCO, TLC and KCCQ scores (**Table 5**). Furthermore, we observed statistically significant correlations of LD, GGO and HAA with PH RV/PA uncoupling (as assessed by tricuspid annular plane systolic excursion [TAPSE] to pulmonary artery systolic pressure). (**Figure 4, Supplementary figure 3 and 4**). Overall, the associations of LD and GGO with these parameters were stronger than those observed for PAWP.

**Figure 4.**
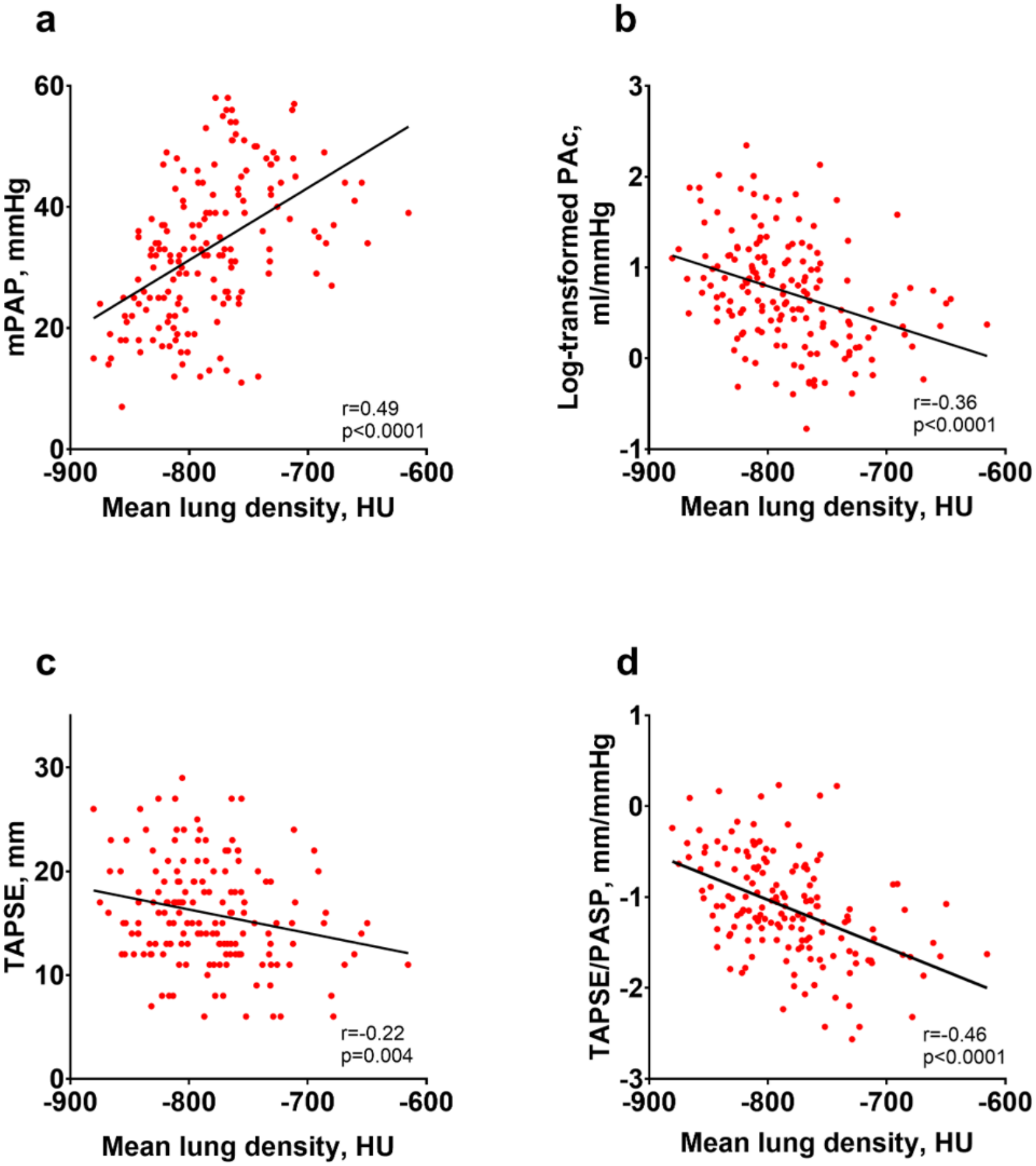
Associations of Hemodynamic Parameters, RV function and RV/PA Coupling with Lung Density in HF patients. Correlations between lung density and **(a)** mean pulmonary artery pressure, **(b)** log-transformed pulmonary arterial compliance, **(c)** TAPSE, and **(d)** log-transformed TAPSE/PASP. Abbreviations: LD: lung density; mPAP: mean pulmonary artery pressure; PA: pulmonary artery; PAc: pulmonary arterial compliance; PASP: pulmonary artery systolic pressure; RV: right ventricle; TAPSE: tricuspid annular plane systolic excursion.

**Table 5.** Correlations between hemodynamic congestion and PCCT-derived parameters with lung function tests and symptoms in HF patients.

| **Variable** | **PAWP** |  | **Mean LD** |  | **GGO** |  |
|  | r | p | r | p | r | p |
|---|---|---|---|---|---|---|
| **Lung function tests** |  |  |  |  |  |  |
| % of predicted FVC | -0.28 | 0.0009 | -0.51 | <0.0001 | -0.41 | <0.0001 |
| % of predicted FEV<sub>1</sub> | -0.26 | 0.002 | -0.37 | <0.0001 | -0.34 | 0.0002 |
| FEV<sub>1</sub>/FVC | -0.07 | 0.41 | 0.18 | 0.52 | 0.05 | 0.57 |
| % of predicted DLCO adjusted for Hb | -0.01 | 0.92 | -0.24 | 0.009 | -0.27 | 0.003 |
| Alveolar volume | -0.03 | 0.75 | -0.42 | <0.0001 | -0.31 | 0.0009 |
| % of predicted total lung capacity | -0.11 | 0.20 | -0.34 | 0.0002 | -0.31 | 0.0009 |
| **Kansas City Cardiomyopathy Questionnaire** |  |  |  |  |  |  |
| KCCQ Q8 dyspnea intensity | -0.22 | 0.004 | -0.27 | 0.0005 | -0.30 | 0.0001 |
| KCCQ Total Symptom Score | -0.13 | 0.09 | -0.23 | 0.004 | -0.23 | 0.004 |
| KCCQ Overall summary score | -0.13 | 0.09 | -0.20 | 0.01 | -0.21 | 0.007 |
| KCCQ Clinical summary Score | -0.12 | 0.12 | -0.23 | 0.004 | -0.22 | 0.005 |

DLCO: diffusing capacity for carbon monoxide; FEV<sub>1</sub>: forced expiratory volume in 1 second; FVC: forced vital capacity; GGO ground glass opacities; Hb: haemoglobin; KCCQ: Kansas City Cardiomyopathy Questionnaire; LD lung density; PAWP pulmonary artery wedge pressure

### 3.5 Prognostic value of quantitative PCCT parameters

Over a median follow-up of 193 days (IQR 85-498), 96 patients (42%) experienced events (45 urgent HTx, 42 LVAD and 9 deaths). In Kaplan–Meier analyses, mean LD, HAA, and GGO above the median were most strongly associated with increased risk of the composite outcome (**Figure 5**). Interestingly, the prognostic impact of PAWP was not statistically significant, suggesting that the pulmonary changes associated with congestion (LD, GGO) have prognostic relevance that extends beyond their primary cause (elevated PAWP).

**Figure 5.**
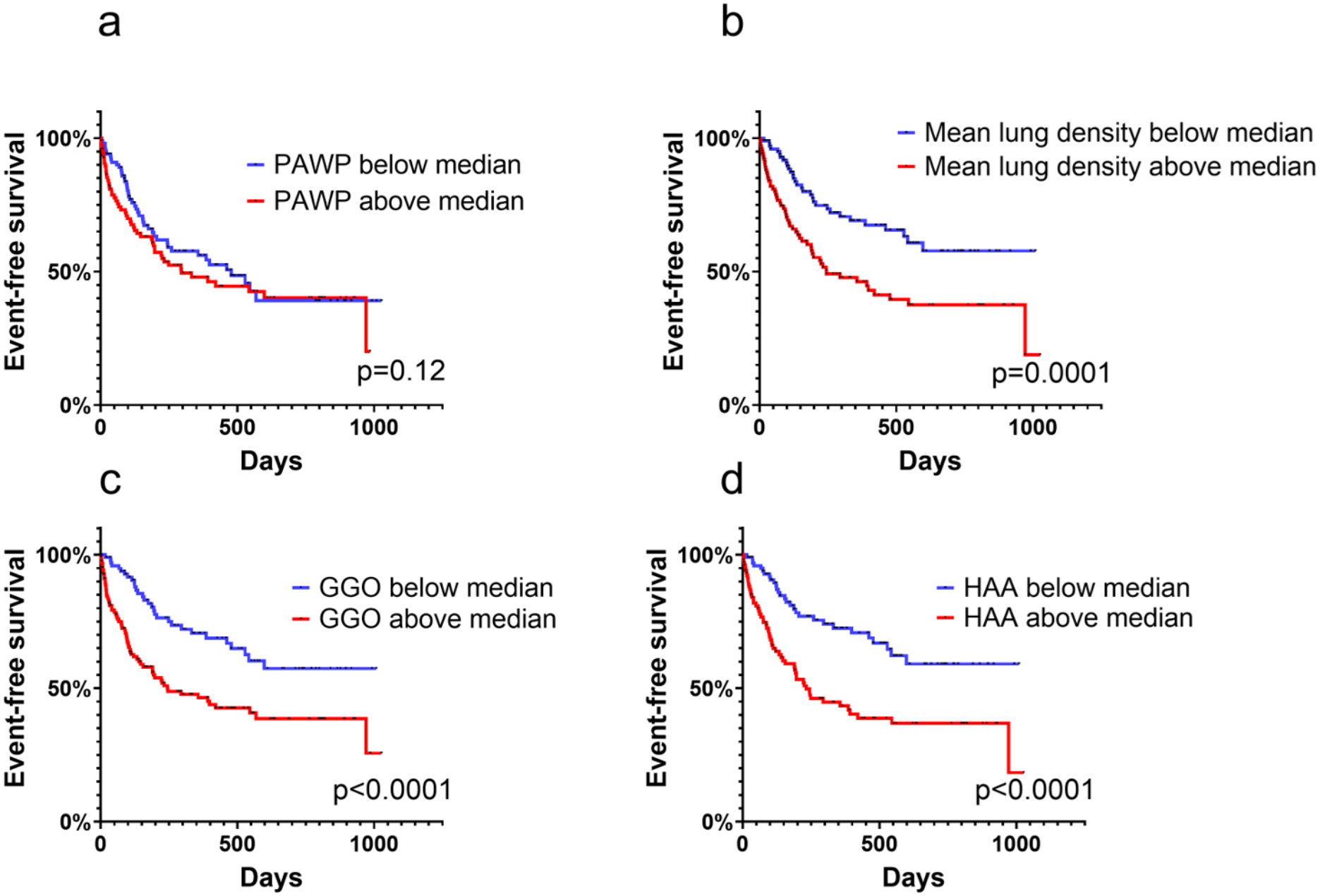
Event-Free Survival According to Mean Lung Density, PAWP, GGO, and HAA Categories. Kaplan-Meier curves showing event-free survival according to **(a)** PAWP, **(b)** mean LD, **(c)** GGO, and **(d)** HAA. The composite endpoint included all-cause death, urgent heart transplantation, or left ventricular assist device implantation. Abbreviations: GGO: ground glass opacities; HAA: high attenuation areas; LD: lung density; PAWP: pulmonary artery wedge pressure

In multivariable Cox proportional hazards analysis adjusted for age, sex, LVEF, log-transformed NT-proBNP, and ischemic HF aetiology (model 1), both LD (adjusted hazard ratio [aHR] 1.33 per 1 SD increase, 95% CI 1.04-1.69; p=0.019) and GGO (aHR 1.28 per 1 SD increase, 95% CI 1.03–1.55; p=0.015) remained independently associated with adverse outcomes (**Table 6**). In contrast, neither PAWP (aHR 1.04 per 1 SD increase, 95% CI 0.84-1.30; p=0.69) nor HAA (aHR 1.23 per 1 SD increase, 95% CI 0.96–1.53; p=0.081) were independently associated with the outcome. In model 2, both LD and GGO were significantly associated with the composite endpoint after additional adjustment for PAWP. LD and GGO were strongly correlated, thus their associations with the composite endpoint were attenuated when both were included simultaneously in the model 3. Further adjustment for COPD/asthma and diabetes in model 4 did not alter associations of LD and GGO with clinical events (**Supplementary table 7**). Together, these findings underscore the importance of increased LD and GGO as markers of HF presence and disease severity, as well as their association with the composite outcome.

**Table 6.**
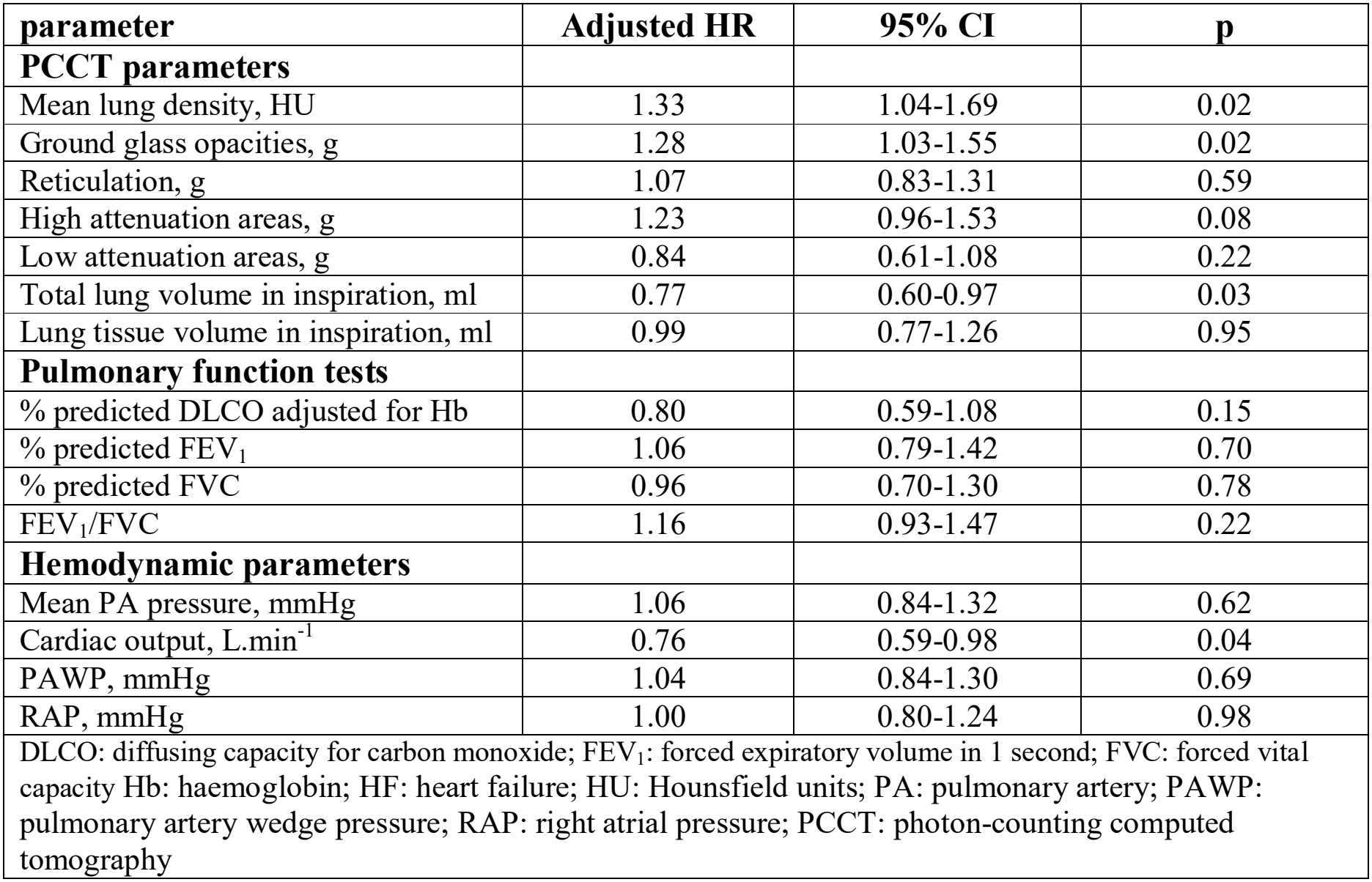
CT-derived, pulmonary function and hemodynamic predictors of the composite endpoint. Multivariable Cox analysis per 1 SD change in variable, adjusted for age, sex, HF etiology, log-transformed NT-proBNP, LV EF) in HF patients

## 4. Discussion

In this prospective study, we used a novel, quantitative PCCT technology to compare lung structure in patients with HF and in non-HF controls and assessed the association of PCCT-derived parameters with hemodynamic parameters, HF symptoms and the composite clinical endpoint of all-cause death, urgent HTx and LVAD implantation. We demonstrated that mean LD, a quantitative marker of lung congestion, was the imaging feature most strongly associated with the presence of HF. Patients with HF also had increased proportions of GGO, HAA and reticulation. Furthermore, mean LD and GGO showed stronger associations with symptom severity, PFT results and composite outcomes than PAWP.

### 4.1 Lung texture abnormalities

Mean LD is a sensitive indicator of pulmonary fluid content that is driven by increases in lung tissue volume and decreases in lung air volume.^18^ To minimize variability due to lung air volume, all patients were scanned during the same phase of the respiratory cycle.

Furthermore, LD on CT, shows a strong correlation with other imaging modalities, including B-lines on ultrasound and lung fluid estimates obtained by remote dielectric sensing technology.^32,33^ While standard lung CT imaging cannot discriminate between water contained within blood vessels and outside lung vessels^18^, higher (i.e. less negative) mean LD values indicate greater lung fluid accumulation.^34^ The relationship between LD and congestion was first described by Kato et al., who reported that patients with HF exhibited LD between –620 and –730 HU (with the most frequent value around –700 HU), compared to –650 to –950 HU (peak around –860 HU) in healthy controls.^35^ These findings are consistent with our results, showing LD of – 787 HU in HF patients versus –833 HU in controls. LD has been tested as treatment target – it decreased (became more negative) after administration of diuretics, inhaled β□-agonists, ultrafiltration, or devices that increase pulmonary lymphatic drainage.^16,36–38^

Quantitative PCCT demonstrated increased areas of GGO in lungs of HF patients, corresponding to increased attenuation on CT due to fluid accumulation in the interstitial tissue or alveoli.^39^ Interstitial GGO is observed in patients with group II as well as group III PH. ^40^ As GGO increase prior to marked elevation in extravascular lung water^41^, it may serve as an early marker of lung congestion. Notably, in our study, HF patients exhibited a significantly greater GGO mass compared with controls, even in cases where LD was below the median (15.6 g [9.1-25.9] vs 7.8 g [2.4-14.0], p=0.0003). We also observed interstitial reticulation in the lungs of patients with HF. Previous trials demonstrated that, during exercise, patients with HF exhibit more extravascular lung water and develop peribronchiolar cuffing along with increased interlobular septal thickening, most prominently in subpleural areas,^42,43^ as well as increases in B-line artifacts on lung ultrasound.^2,13^ HAA were also increased in HF patients, likely reflecting oedematous lung tissue. Imamura et al. showed that percentage of HAA correlated with remote dielectric sensing values in a trial assessing hospitalized patients with and without HF.^44^

### 4.2 Beyond filling pressures: determinants of increased LD in HF

Mean LD was strongly correlated with PAWP, but PAWP explained only a portion of the variability in LD. Thus, additional factors beyond elevated filling pressures may contribute to increased LD. Potential contributors include structural changes such as lung fibrosis. We observed a strong association between inflammation and LD that was independent of PAWP, with CRP emerging as additional predictor of LD. CRP is released by the liver in response to IL-6, and we have recently identified that lungs in patients with HFrEF, and particularly those with pulmonary vascular disease, actively release IL-6.^29^ This is particularly notable in that IL-6 levels are associated with increased risk of worsening of HF and mortality independent of natriuretic peptides.^45,46^ It is plausible that activation of IL-6 pathway may contribute to increased endothelial permeability and intrapulmonary fluid distribution in patients with HF, thereby contributing to increased congestion. Whether these changes are modifiable by IL-6 targeting therapies warrants further investigation.^47^

sTfR was another significant predictor of LD. Unlike conventional iron indices, sTfR is less affected by inflammation and is considered one of the most reliable markers of iron deficiency (ID).^48^ A recent study demonstrated that patients with ID exhibited more pronounced pulmonary congestion, supporting our findings.^49^ Ischemic aetiology of HF was an independent predictor of LD. This association cannot be attributed to the severity of HF, as hemodynamic parameters and natriuretic peptide levels were comparable between ischemic and non-ischemic patients.

### 4.3 Association with outcomes

Mean LD and GGO were independently associated with composite outcome after adjusting for clinically relevant variables, whereas PAWP was not. This suggests that the pulmonary abnormalities detected by PCCT may be more prognostically relevant than a single PAWP measurement itself. Indeed, PAWP fluctuates significantly in response to acute hemodynamic optimisation or decompensation, while lung structural abnormalities described here may reflect more persistent consequences of congestion.

### 4.4 Clinical Implications

PFT are well-established predictors of mortality both in the general population and in patients with HF.^50,51^ In our study, mean LD and GGO showed significant correlations with FVC, FEV_1,_ TLC and DLCO and, but not with FEV_1_/FVC. These findings suggest that an obstructive ventilatory pattern alone is not a sensitive indicator of pulmonary congestion. In contrast, previous studies found that reduced DLCO and a restrictive pattern were characteristic of HF patients with “wet lungs”.^3,4^ Importantly, PFT abnormalities and measures of dyspnoea correlated more strongly with mean LD and GGO than with PAWP, suggesting that PCCT-derived pulmonary abnormalities may be more closely related to symptoms and functional pulmonary impairment than hemodynamic congestion in HF.^15,52^ This interpretation is supported by the stronger association of LD to symptom burden and composite endpoint compared to elevated PAWP in the present study. Indeed, a prior study demonstrated that mean LD provided additional prognostic value for adverse outcomes beyond B-type natriuretic peptide, that serves as non-invasive marker of PAWP.^12^

Our data suggest that mean LD, GGO, HAA and reticulation may serve as imaging markers of HF and could facilitate automated identification of patients with high risk of HF on chest CT scans obtained for other clinical indications, such as lung cancer screening and evaluation of dyspnoea. However, we acknowledge that the patients with HF enrolled in our study had more advanced HF, and further study is warranted in a population with dyspnoea of unclear aetiology to properly assess diagnostic utility.

### 4.5 Limitations

Several limitations of our study should be acknowledged. The cohort consisted predominantly of male patients with HFrEF; therefore, the findings may not be generalizable to HFpEF, or women with HF. Hemodynamic assessment was performed only at rest, and the relationship between hemodynamics and lung structural changes may be more pronounced during exercise.^2,13,42^ In addition, the CT analysis did not include measurements of cardiac size, left atrial dimensions, or coronary calcifications, which could have served as surrogate markers of left heart disease. Furthermore, quantitative PCCT analysis did not include pericardial and pleural effusions or aorta-to-pulmonary artery diameter ratio. In our current analysis, we averaged densities across both lung fields without addressing regional differences. Since the AI analysis did not incorporate raw spectral information on voxel composition, access to full spectral data may further improve characterisation of pulmonary structure. Finally, our findings may not be applicable to patients with coexisting significant pulmonary disease, as these individuals were excluded from the study.

## 5. Conclusions

Quantitative PCCT identifies increased mean LD and interstitial abnormalities in HF patients, that were associated with hemodynamic congestion, impaired pulmonary function, and adverse clinical outcomes. Association of LD and GGO with the composite endpoint persisted after adjusting for PAWP as well as established prognostic variables, suggesting that PCCT may capture lung changes not fully reflected by resting filling pressures. Future studies are warranted to validate PCCT-derived parameters as non-invasive markers of pulmonary congestion and as potential endpoints for studies evaluating decongestive therapies.

## Acknowledgments

The authors thank the participants of this study.

## Video legends

**Video 1 Rotation video of AI analysis of lung interstitial abnormalities**

## References

1. Chase SC, Wheatley CM, Olson LJ et al. Impact of chronic systolic heart failure on lung structure-function relationships in large airways. Physiol Rep 2016;4.

2. Omote K, Sorimachi H, Obokata M et al. Pulmonary vascular disease in pulmonary hypertension due to left heart disease: pathophysiologic implications. Eur Heart J 2022;43:3417–3431.

3. Melenovsky V, Andersen MJ, Andress K, Reddy YN, Borlaug BA. Lung congestion in chronic heart failure: haemodynamic, clinical, and prognostic implications. Eur J Heart Fail 2015;17:1161–71.

4. Magnussen H, Canepa M, Zambito PE, Brusasco V, Meinertz T, Rosenkranz S. What can we learn from pulmonary function testing in heart failure? Eur J Heart Fail 2017;19:1222– 1229.

5. Tedford RJ, Hassoun PM, Mathai SC et al. Pulmonary capillary wedge pressure augments right ventricular pulsatile loading. Circulation 2012;125:289–97.

6. Rosenkranz S, Gibbs JS, Wachter R, De Marco T, Vonk-Noordegraaf A, Vachiéry JL. Left ventricular heart failure and pulmonary hypertension. Eur Heart J 2016;37:942–54.

7. Obokata M, Reddy YNV, Melenovsky V, Pislaru S, Borlaug BA. Deterioration in right ventricular structure and function over time in patients with heart failure and preserved ejection fraction. Eur Heart J 2019;40:689–697.

8. Melenovsky V, Hwang SJ, Lin G, Redfield MM, Borlaug BA. Right heart dysfunction in heart failure with preserved ejection fraction. Eur Heart J 2014;35:3452–62.

9. Dupont M, Mullens W, Skouri HN et al. Prognostic role of pulmonary arterial capacitance in advanced heart failure. Circ Heart Fail 2012;5:778–85.

10. Gąsecka A, Siniarski A. Addressing ‘Residual Congestion’ to Improve Prognosis After Acute Heart Failure Decompensation. Card Fail Rev 2025;11:e06.

11. Lala A, McNulty SE, Mentz RJ et al. Relief and Recurrence of Congestion During and After Hospitalization for Acute Heart Failure: Insights From Diuretic Optimization Strategy Evaluation in Acute Decompensated Heart Failure (DOSE-AHF) and Cardiorenal Rescue Study in Acute Decompensated Heart Failure (CARESS-HF). Circ Heart Fail 2015;8:741–8.

12. Uzui H, Kataoka T, Ishida T et al. Abstract 12380: Importance of Quantifying Lung Fluid Status in Patients With Heart Failure Using Chest Computed Tomography. Circulation 2023;148:A12380–A12380.

13. Reddy YNV, Obokata M, Wiley B et al. The haemodynamic basis of lung congestion during exercise in heart failure with preserved ejection fraction. Eur Heart J 2019;40:3721– 3730.

14. Salah HM, Biegus J, Ponikowski PP, Fudim M. Role of Lymphatics in Heart Failure. J Soc Cardiovasc Angiogr Interv 2023;2:101204.

15. Ceelen DCH, Ter Maaten JM, Voordes GHD et al. Clinical profiles and prognostic impact of residual intravascular and tissue congestion in acute heart failure. Eur J Heart Fail 2025;27:3123–3133.

16. Chase SC, Fermoyle CC, Wheatley CM, Schaefer JJ, Olson LJ, Johnson BD. The effect of diuresis on extravascular lung water and pulmonary function in acute decompensated heart failure. ESC Heart Fail 2018;5:364–371.

17. Jain CC, Tschirren J, Reddy YNV, Melenovsky V, Redfield M, Borlaug BA. Subclinical Pulmonary Congestion and Abnormal Hemodynamics in Heart Failure With Preserved Ejection Fraction. JACC Cardiovasc Imaging 2022;15:629–637.

18. Lindow T, Quadrelli S, Ugander M. Noninvasive Imaging Methods for Quantification of Pulmonary Edema and Congestion: A Systematic Review. JACC Cardiovasc Imaging 2023;16:1469–1484.

19. Sieren JP, Newell JD, Jr., Barr RG et al. SPIROMICS Protocol for Multicenter Quantitative Computed Tomography to Phenotype the Lungs. Am J Respir Crit Care Med 2016;194:794–806.

20. Ceridon ML, Snyder EM, Strom NA, Tschirren J, Johnson BD. Influence of rapid fluid loading on airway structure and function in healthy humans. J Card Fail 2010;16:175–85.

21. Kirby M, Yin Y, Tschirren J et al. A Novel Method of Estimating Small Airway Disease Using Inspiratory-to-Expiratory Computed Tomography. Respiration 2017;94:336–345.

22. Douek PC, Boccalini S, Oei EHG et al. Clinical Applications of Photon-counting CT: A Review of Pioneer Studies and a Glimpse into the Future. Radiology 2023;309:e222432.

23. Graham BL, Brusasco V, Burgos F et al. 2017 ERS/ATS standards for single-breath carbon monoxide uptake in the lung. Eur Respir J 2017;49.

24. Graham BL, Steenbruggen I, Miller MR, et al. Standardization of Spirometry 2019 Update. An Official American Thoracic Society and European Respiratory Society Technical Statement. Am J Respir Crit Care Med 2019;200:e70–e88.

25. Nelson RE, Richards JB. Breathing, Obstruction, Restriction, and Gas Exchange: A Pulmonary Function Testing Interpretation Framework for Novice Learners. ATS Sch 2023;4:230–240.

26. Lang RM, Badano LP, Mor-Avi V et al. Recommendations for cardiac chamber quantification by echocardiography in adults: an update from the American Society of Echocardiography and the European Association of Cardiovascular Imaging. J Am Soc Echocardiogr 2015;28:1–39.e14.

27. Spertus John A, Jones Philip G, Sandhu Alexander T, Arnold Suzanne V. Interpreting the Kansas City Cardiomyopathy Questionnaire in Clinical Trials and Clinical Care. JACC 2020;76:2379–2390.

28. Rosenkranz S, Preston IR. Right heart catheterisation: best practice and pitfalls in pulmonary hypertension. European Respiratory Review;24:642–652.

29. Melenovsky V, Jarolim P, Kutilkova E et al. Transpulmonary Proteome Gradients Identify Pathways Involved in Pulmonary Vascular Disease Due To Heart Failure. Circulation: Heart Failure;0:e013208.

30. Melenovsky V, Kotrc M, Borlaug BA et al. Relationships between right ventricular function, body composition, and prognosis in advanced heart failure. J Am Coll Cardiol 2013;62:1660–1670.

31. Køber L, Adamo M, Ruwald A-C et al. 2026 ESC Guidelines for the management of heart failure: Developed by the task force for the management of heart failure of the European Society of Cardiology (ESC)With the special contribution of the Heart Failure Association (HFA) of the ESCEndorsed by the European Association for Cardio-Thoracic Surgery (EACTS). European Heart Journal 2026;47:5346–5457.

32. Baldi G, Gargani L, Abramo A et al. Lung water assessment by lung ultrasonography in intensive care: a pilot study. Intensive Care Medicine 2013;39:74–84.

33. Amir O, Azzam ZS, Gaspar T et al. Validation of remote dielectric sensing (ReDS™) technology for quantification of lung fluid status: Comparison to high resolution chest computed tomography in patients with and without acute heart failure. Int J Cardiol 2016;221:841–6.

34. Lange NR, Schuster DP. The measurement of lung water. Crit Care 1999;3:R19–r24.

35. Kato S, Nakamoto T, Iizuka M. Early diagnosis and estimation of pulmonary congestion and edema in patients with left-sided heart diseases from histogram of pulmonary CT number. Chest 1996;109:1439–45.

36. Nuche J, García-Cosío Carmena MD, Biegus J et al. Safety and Feasibility of the eLymTM System for Interstitial Decongestion in Acute Decompensated Heart Failure: Primary results of the DELTA-HF trial. Eur J Heart Fail 2026.

37. Metry G, Wegenius G, Wikström B et al. Lung density for assessment of hydration status in hemodialysis patients using the computed tomographic densitometry technique. Kidney International 1997;52:1635–1644.

38. Reddy YNV, Obokata M, Koepp KE, Egbe AC, Wiley B, Borlaug BA. The β-Adrenergic Agonist Albuterol Improves Pulmonary Vascular Reserve in Heart Failure With Preserved Ejection Fraction. Circ Res 2019;124:306–314.

39. Barile M. Pulmonary Edema: A Pictorial Review of Imaging Manifestations and Current Understanding of Mechanisms of Disease. Eur J Radiol Open 2020;7:100274.

40. Borlaug BA, Larive B, Frantz RP et al. Pulmonary hypertension across the spectrum of left heart and lung disease. Eur J Heart Fail 2024;26:1642–1651.

41. Scillia P, Delcroix M, Lejeune P et al. Hydrostatic pulmonary edema: evaluation with thin-section CT in dogs. Radiology 1999;211:161–8.

42. Brasileiro FC, Vargas FS, Kavakama JI, Leite JJ, Cukier A, Préfaut C. High-resolution CT scan in the evaluation of exercise-induced interstitial pulmonary edema in cardiac patients. Chest 1997;111:1577–82.

43. Fermoyle CC, Stewart GM, Borlaug BA, Johnson BD. Effects of exercise on thoracic blood volumes, lung fluid accumulation, and pulmonary diffusing capacity in heart failure with preserved ejection fraction. Am J Physiol Regul Integr Comp Physiol 2020;319:R602–r609.

44. Imamura T, Gonoi W, Hori M et al. Validation of Noninvasive Remote Dielectric Sensing System to Quantify Lung Fluid Levels. J Clin Med 2021;11.

45. Docherty Kieran F, McDowell K, Welsh P et al. Interleukin-6 in Heart Failure With Reduced Ejection Fraction and the Effect of Dapagliflozin. JACC: Heart Failure 2025;13:102393.

46. Mooney L, Jackson CE, Adamson C et al. Adverse Outcomes Associated With Interleukin-6 in Patients Recently Hospitalized for Heart Failure With Preserved Ejection Fraction. Circulation: Heart Failure 2023;16:e010051.

47. Mendieta G, Ridker PM, Borlaug BA et al. Ziltivekimab in heart failure with preserved and mildly reduced ejection fraction: rationale and design of the ATHENA and HERMES trials. Eur J Heart Fail 2026.

48. Sierpinski R, Josiak K, Suchocki T et al. High soluble transferrin receptor in patients with heart failure: a measure of iron deficiency and a strong predictor of mortality. Eur J Heart Fail 2021;23:919–932.

49. De Biase N, Del Punta L, L’Hoyes W et al. Associations of iron deficiency with cardiac function, congestion, exercise capacity and prognosis in heart failure. Eur J Heart Fail 2025;27:889–900.

50. Min KB, Min JY. Reduced lung function, C-reactive protein, and increased risk of cardiovascular mortality. Circ J 2014;78:2309–16.

51. Iversen KK, Kjaergaard J, Akkan D et al. The prognostic importance of lung function in patients admitted with heart failure. Eur J Heart Fail 2010;12:685–91.

52. Boorsma EM, Ter Maaten JM, Damman K et al. Congestion in heart failure: a contemporary look at physiology, diagnosis and treatment. Nat Rev Cardiol 2020;17:641– 655.

