## Supplementary material for "Effects of Congestion on Lung Structure in Heart Failure: Insights from quantitative photon-counting computed tomography": Suppl.material

**Supplement 1: Methods**

**Pulmonary function tests:** Full-effort spirometry was performed in triplicate with the goal of between-test differences <10 %. DLCO is reported as a mean of two acceptable manoeuvres with the goal of < two mL·min^−1^·mmHg^−1^ (0.67 mmol·min^−1^·kPa^−1^) between-test variability.(24) The carbon monoxide transfer coefficient (KCO) was calculated as DLCO divided by alveolar volume (VA) and reported in mL·min⁻¹·mmHg⁻¹·L⁻¹.

**PCCT:** Scans were acquired at 120 kV, with effective tube current–time products of 115 milliampere-seconds (mAs) for inspiratory scans and 65 mAs for expiratory scans. The length of scan in z-axis was determined from the antero-posterior topogram to cover whole lungs. Scanning included the following parameters: slice thickness 0.8 mm, increment 0.5 mm, matrix 512 x 512, mediastinal kernel Br36 and lung kernel Bl60. In cases with metallic implants, iMAR reconstructions were done. Field of view was based on the width of patients to cover whole lungs in x and y axes. Scans were processed by an automated, deep-learning based algorithm for segmenting the lung region of interest (ROI), inclusive of all parenchyma, airways, pulmonary vasculature, etc. Manual adjustments of the ROIs were made where necessary. Lung volume estimates and density histogram characteristics were calculated based on the full lung ROI for each scan. The tissue and air volume components were computed as weighted sums of all lung voxels, with weights determined by a linearly interpolated parameterisation of the HU density at each voxel over a scale from -1000 HU (pure air) to 65 HU (pure tissue/blood). Blood volume was defined as all voxels in the 13-50 HU range, whereas water volume included all voxels in the –10 - 10 HU range. An additional automated algorithm for segmenting pulmonary vasculature based on structural gradients was applied to the inspiratory lung ROIs to estimate pulmonary vascular volume. For biomarkers pertaining to inspiratory or expiratory scan pairs, a one-way spatial mapping from each voxel in the expiratory scan to its corresponding anatomical location in the inspiratory scan was computed via deformable image registration. This mapping was used for local density comparisons between inspiration and expiration, which are the basis of the DPM calculations.^21^ In addition, various geometric properties of the deformation field were extracted as biomechanical measures.^58^ Local biomechanical characteristics were extracted from the inspiratory-expiratory deformation field as the Jacobian determinant (relative local volume change) and anisotropic deformation index (ADI – an index of tissue elasticity based on non-uniformity of deformation).(30)

**Supplementary table 1 Description of CT scanning protocol**

| Purpose of Scan  Range | Routine |
| --- | --- |
| Scan Type | Spiral, Dual Source |
| Patient Type | Adult |
| Organ Type | Thorax |
| Additional Settings | Q+UHR |
| Det. Configuration | 120 X 0.2 MM |
| Rotation Time(s) | 0.5 |
| CARE Dose | ON |
|  | Strengths set to “Average” |
| kVp | 120 kVp |
|  | Auto kV select turned OFF |
| CARE keV IQ Level | 19 |
| Target CTDIvol (mGy) | 2.4 mGy |
| Pitch | 1.0 |
| SFOV | 500 mm |

**Supplementary table 2**

**Description of reconstruction of CT images for inspiratory and expiratory scans**

| Algorithm | Qr40 |
| --- | --- |
| Quantum IR | QIR1 |
| Recon Mode | Standard |
| Slice Thickness (mm) | 0.8 |
| Slice Interval (mm) | 0.6 |
| Pixel Size (mm) | 0.78 |
| Matrix | 512 x 512 |
| DFOV (Display Field of View) | 400 mm |

**Supplementary table 3 Baseline characteristics of HF patients and control patients, excluding patients with a history of COPD/asthma**

| **Variable** | **Controls**  **n=43** | **Heart failure**  **n=155** | **age-adjusted p** |
| --- | --- | --- | --- |
| Age, y | 52.7 ± 9.3 | 58.4 ± 11.1 | - |
| Male sex, % | 31 (72) | 132 (85.2) | 0.04 |
| Height, cm | 177 ± 8.3 | 176 ± 8.6 | 0.97 |
| Weight, kg | 88.7 ± 17.7 | 87.4 ± 16.4 | 0.68 |
| BMI, kg.m^-2^ | 28.2 ± 4.9 | 28.0 ± 4.5 | 0.60 |
| NYHA grade I/II/III/IV, % | N/A | 1/28/66/5 | N/A |
| NT-proBNP, pg.mL^-1^ (median, IQR) | 38 (19-73) | 3068 (1580-6638) | <0.0001 |
| KCCQ total symptom score | 95 ± 8 | 61.7 ± 25.2 | <0.0001 |
| KCCQ overall summary score | 94 ± 10 | 51.1 ± 23.3 | <0.0001 |
| HF etiology (DCM, CAD), % | - | 60/40 | N/A |
| HFrEF, HFpEF, % | - | 90/10 | N/A |
| HF duration, y (median, IQR) | - | 6.0 (1.9-10.2) | N/A |
| History of hypertension, % | 32 | 37.0 | 0.42 |
| History of diabetes, % | 12 | 29.7 | 0.06 |
| History of pulmonary embolism, % | 0 | 4.5 | 0.06 |
| eGFR, CKD-EPI, ml.min^-1^.1.73m^-2^ | 87 ± 12.0 | 63.3 ± 22.1 | <0.0001 |
| Systolic blood pressure, sitting, mmHg | 127 ± 16 | 106 ± 16.9 | <0.0001 |
| Diastolic blood pressure, sitting, mmHg | 82 ± 9 | 70.7 ± 10.7 | <0.0001 |
| Heart rate, sitting, bpm^-1^ | 68 ± 13 | 77.1 ± 13.1 | 0.0002 |
| % of patients receiving BB/RASi/MRA/SGLT2i* | 5/29/0/0 | 74/82/87/87 | N/A |
| Furosemide daily dose, mg | - | 93.8 (40-176.3) | N/A |
| **Right heart catheterization**** | | | |
| RAP, mmHg | 5.1 ± 3.7 | 9.0 ± 5.2 | 0.02 |
| Mean PA pressure, mmHg | 15.7 ± 4.5 | 32.8 ± 12.1 | <0.0001 |
| PAWP, mmHg | 8.4 ± 4.1 | 20.6 ± 8.5 | <0.0001 |
| Pulmonary vascular resistance, W.u. | 1.2 ± 0.33 | 3.4 ± 2.4 | 0.002 |
| Cardiac output, L.min^-1^ | 6.5 ± 2.6 | 3.9 ± 1.0 | <0.0001 |
| **Echocardiography** | | | |
| Left ventricle end-diastolic diameter, mm | 50 ± 4.1 | 69.6 ± 11.1 | <0.0001 |
| Left ventricular EF, % | 63 ± 2.8 | 25.6 ± 12.6 | <0.0001 |
| Left atrial volume index , ml.m^-2^ | 30 ± 10 | 64.1 ± 23.1 | <0.0001 |
| RV dysfunction grade, 0-4 | 0 ± 0 | 2.1 ± 1.3 | <0.0001 |
| RVD 1, mm | 37 ± 4.1 | 45.6 ± 7.4 | <0.0001 |
| Mitral regurgitation grade, 0-4 | 0.72 ± 0.50 | 2.5 ± 1.3 | <0.0001 |
| Tricuspid regurgitation grade, 0-4 | 0.95 ± 0.38 | 2.1 ± 1.0 | <0.0001 |
| **Pulmonary function tests** |  |  |  |
| FVC, L | 4.6 ± 0.8 | 3.5 ± 1.0 | <0.0001 |
| FEV_1_, L | 3.6 ± 0.7 | 2.5 ± 0.8 | <0.0001 |
| FEV_1_/FVC | 0.78 ± 0.07 | 0.73 ± 0.08 | 0.006 |
| DLCO adjusted for hemoglobin, ml.min^-1^.mmHg^-1^ | 29 ± 6.1 | 20.7 ± 6.1 | <0.0001 |
| KCO, ml.min^-1^.mmHg^-1^.L^-1^ | 5.0 ± 1.2 | 4.1 ± 1.0 | <0.0001 |
| Total lung capacity, L | 6.1 ± 1.1 | 5.4 ± 1.4 | 0.02 |
| * RASi: ACEi or ARB or ARNi; ** Invasive hemodynamics available from 16 controls subjects .BB: betablocker; BMI: Body mass index; ; CAD: coronary artery disease; COPD: chronic obstructive pulmonary disease; DCM: dilated cardiomyopathy; DLCO: diffusing capacity for carbon monoxide; eGFR CKD-EPI: estimated glomerular filtration, chronic kidney disease epidemiology collaboration; FEV_1_ forced expiratory volume in 1 second; FVC: forced vital capacity; HF: Heart failure; HFrEF: heart failure with reduced ejection fraction; HFmrEF: heart failure with mildly reduced ejection fraction; HFpEF: heart failure with preserved ejection fraction; KCCQ: Kansas City Cardiomyopathy Questionnaire; KCO: carbon monoxide transfer coefficient; MRA: mineralocorticoid receptor antagonist; NYHA: New York Heart Association; PAWP: pulmonary artery wedge pressure; RAS: renin-angiotensin system; RAP right atrial pressure; RV right ventricle; RVD: right ventricular diameter; SGLT2i: sodium-glucose cotransport 2 inhibitor. | | | |

**Supplementary table 4 Baseline characteristics of HFrEF and HFpEF patients**

|  | **HFrEF**  **n=164** | **HFpEF**  **n=22** | **Age-adjusted p** |
| --- | --- | --- | --- |
| Age, y | 57.6 ± 10.4 | 68.2 ± 11.5 | - |
| Male sex, % | 141 (86%) | 12 (54.6%) | 0.003 |
| Height, cm | 176.6 ± 8.8 | 169.5 ± 11.0 | 0.01 |
| Weight, kg | 87.8 ± 18.2 | 89.9 ± 16.9 | 0.67 |
| BMI, kg.m^-2^ | 28.0 ± 4.7 | 31.3 ± 5.7 | 0.02 |
| NYHA grade I/II/III/IV, % | 1/28/65/6 | 5/18/77/0 | < 0.0001 |
| NT-proBNP, pg, mL^-1^ (median, IQR) | 3051 (1486-6223) | 2023 (941.5-3157) | 0.01 |
| History of hypertension, % | 59 (36.2%) | 16 (76.2%) | 0.14 |
| History of DM, % | 55 (33.5%) | 7 (31.8%) | 0.03 |
| History of COPD/asthma, % | 25 (15.2%) | 5 (23.8%) | 0.003 |
| eGFR, CKD-EPI, ml.min^-1^.1.73m^-2^ | 64.3 ± 22.3 | 53.5 ± 19.3 | 0.68 |
| SBP, sitting, mmHg | 104.2 ± 15.0 | 123.1 ± 18.9 | < 0.0001 |
| DBP, sitting, mmHg | 70.3 ± 10.6 | 75.7 ± 9.3 | 0.14 |
| HR, sitting, bpm | 78.1 ± 13.1 | 73.5 ± 11.7 | 0.06 |
| % of patients receiving BB/RASi/MRA/SGLT2i* | 82/79/91/89 | 86/43/57/57 | < 0.0001 for all |
| Furosemide daily dose, mg | 86.9 (40-159.1) | 125 (40-227.5) | 0.65 |
| **Hemodynamic data** |  |  |  |
| RAP, mmHg | 9.0 ± 5.4 | 12.1 ± 5.3 | 0.05 |
| Mean PA, mmHg | 32.8 ± 11.7 | 37.4 ± 13.8 | 0.24 |
| PVR, W.u. | 3.3 ± 2.1 | 4.1 ± 3.1 | 0.38 |
| PAWP, mmHg | 21.2 ± 8.6 | 19.7 ± 8.6 | 0.35 |
| Cardiac output, L.min^-1^ | 3.8 ± 0.9 | 4.8 ± 1.3 | < 0.0001 |
| **Pulmonary function tests** |  |  |  |
| FVC, L | 3.5 ± 1.0 | 2.7 ± 0.9 | 0.07 |
| FEV_1,_ L | 2.5 ± 0.76 | 1.9 ± 0.61 | 0.07 |
| FEV_1_/FVC | 0.73 ± 0.09 | 0.72 ± 0.07 | 0.77 |
| DLCO adjusted for Hb, ml.min^-1^.mmHg^-1^ | 20.9 ± 6.3 | 17.4 ± 5.7 | 0.22 |
| KCO, ml.min^-1^.mmHg^-1^.L^-1^ | 4.15 ± 0.09 | 3.77 ± 0.21 | 0.62 |
| Total lung capacity, L | 5.4 ± 1.4 | 4.6 ± 1.0 | 0.08 |
| **PCCT data** |  |  |  |
| Total inspiratory lung volume, ml | 5489 ± 1244 | 4612 ± 1210 | 0.03 |
| Lung tissue volume, ml | 1035 (900-1200) | 867 (742-1203) | 0.09 |
| Air lung volume, ml | 4325 ± 1141 | 3662 ± 1015 | 0.04 |
| Mean lung density, HU | - 788.6 (-820.8 to -757.5) | -769.3 (-808.8 to -756.3) | 0.98 |
| Ground glass opacities, g | 48.3 (17.9-116.3) | 53.0 (23.8-105.7) | 0.62 |
| Reticulation, g | 40.5 (19.8-66.7) | 50.1 (24.6-82.4) | 0.82 |
| Consolidations, g | 0.48 (0.16-1.03) | 0.76 (0.33-0.99) | 0.53 |
| HAA, g | 266.7 (212.1-354.7) | 241.9 (195.5-318.2) | 0.36 |
| LAA, g | 1.36 (0.55-4.30) | 1.03 (0.51-2.45) | 0.46 |
| * RASi: ACEi or ARB or ARNi .BB: betablocker; BMI: Body mass index; CAD: coronary artery disease; COPD: chronic obstructive pulmonary disease; DLCO: diffusing capacity for carbon monoxide; eGFR CKD-EPI: estimated glomerular filtration, chronic kidney disease epidemiology collaboration; FEV_1_ forced expiratory volume in 1 second; FVC: forced vital capacity; HAA: high attenuation areas; Hb: haemoglobin; HFrEF: heart failure with reduced ejection fraction; HFpEF: heart failure with preserved ejection fraction; KCO: carbon monoxide transfer coefficient; LAA: low attenuation areas; MRA: mineralocorticoid receptor antagonist; NYHA: New York Heart Association; PAWP: pulmonary artery wedge pressure; PCCT photon-counting computed tomography; RAS: renin-angiotensin system; SGLT2i: sodium-glucose cotransport 2 inhibitor. | | | |

**Supplementary Table 5 Quantitative PCCT of lung parenchyma excluding patients with asthma/COPD**

| **Variable** | **Controls**  **n=43** | **Heart failure**  **n=155** | **age-adjusted**  **p** |
| --- | --- | --- | --- |
| **Parameters derived from inspiratory scan** | | | |
| Total inspiratory lung volume, ml | 5633 ± 1050 | 5311 ± 1231 | 0.22 |
| Lung tissue volume, ml | 864 (792-974) | 1018 (880-1199) | <0.0001 |
| Lung air volume, ml | 4762 ± 969 | 4256 ± 1121 | 0.02 |
| Mean lung density, HU | -833 (-855 to -820) | -788 (-818 to -757) | <0.0001 |
| Lung density skewness | 3.5 ± 0.36 | 3.0 ± 0.53 | <0.0001 |
| Lung density kurtosis | 13.9 (12.1-16.0) | 10.4 (8.0-13.2) | <0.0001 |
| Density < -910 HU, % of lungs | 21.2 (13.3-38.1) | 6.7 (2.9-13.4) | <0.0001 |
| Density < -856 HU, % of lungs | 65.1 (58.7-76.7) | 38.5 (22.4-56.2) | <0.0001 |
| Density < -250 HU, % of lungs | 97.9 (97.6-98.1) | 97.1 (96.4-97.9) | <0.0001 |
| HU-value 15.^th^ percentile | - 917 (-932 to -907) | -893 (-908 to -870) | <0.0001 |
| **Parameters derived from inspiratory and expiratory scan** | | | |
| Total expiratory lung volume, ml | 3187 ± 956 | 3371 ± 801 | 0.36 |
| Expiratory-to-inspiratory volume ratio | 0.57 ± 0.13 | 0.65 ± 0.14 | 0.01 |
| Air trapping expiratory lung volume by DPM, % | 19 (12-40) | 25.7 (18.1-40.3) | 0.50 |
| Emphysema expiratory lung volume by DPM, % | 1.6 (0.45-5.2) | 0.81 (0.15-1.9) | 0.001 |
| Mean lung tissue Jacobian determinant | 1.8 ± 0.37 | 1.56 ± 0.29 | 0.001 |
| Anisotropic deformation index | 0. 38 ± 0.13 | 0.33 ± 0.11 | 0.02 |
| **Lung interstitial abnormalities** | | | |
| Ground glass opacities, g | 9.1 (3.3-21) | 49.4 (18.2-111.8) | 0.0001 |
| Reticulation, g | 8.4 (4.9-18) | 42.2 (19.8-66.1) | <0.0001 |
| Consolidations, g | 0.2 (0.05-0.5) | 0.53 (0.18-1.0) | 0.33 |
| High attenuation areas, g | 192 (174-221) | 260 (210-349) | <0.0001 |
| Low attenuation areas, g | 4.2 (1.9- 11) | 1.2 (0.5-3.7) | 0.0003 |
| DPM: Disease probability measure; HU: Hounsfield units; PCCT: photon-counting computed tomography | | | |

**Supplementary Table 6** **Predictors of log-transformed HAA mass in HF patients: Univariable and Multivariable Linear Regression Analysis per 1 SD change of variables**

|  | **univariate** | | | | **Multivariable model (r^2^ adjusted 0.48, RMSE 0.26, p<0.0001)** | | |
| --- | --- | --- | --- | --- | --- | --- | --- |
| **parameter** | **beta** | **95% CI** | **r^2^** | **p** | **beta** | **95% CI** | **p** |
| PAWP, mmHg | 0.20 | 0.15-0.24 | 0.28 | <0.0001 | **0.17** | **0.13-.022** | **<0.0001** |
| RAP, mmHg | 0.14 | 0.09-0.19 | 0.16 | <0.0001 | - |  |  |
| Cardiac output, L.min^-1^ | 0.03 | -0.02-0.08 | 0.007 | 0.027 | **0.06** | **0.01-0.10** | **0.01** |
| Heart rate from ECG, bpm | 0.08 | 0.03-0.14 | 0.05 | 0.004 | - |  |  |
| LV EF, % | -0.04 | -0.10-0.01 | 0.01 | 0.13 |  |  |  |
| Mitral regurgitation grade (0-4) | 0.04 | -0.01-0.10 | 0.01 | 0.13 | - |  |  |
| Left atrial volume index, ml.m^-2^ | 0.07 | 0.01-0.12 | 0.04 | 0.01 | **0.06** | **0.01-0.10** | **0.01** |
| Age, years | 0.02 | -0.04-0.07 | 0.002 | 0.58 | **-** |  |  |
| Sex (female=1) | 0.26 |  | 0.07 | 0.0007 | **-** |  |  |
| BMI, kg.m^-2^ | 0.06 | 0.01-0.11 | 0.03 | 0.03 | - |  |  |
| COPD or asthma (any=1) | -0.04 | -0.19-0.11 | 0.002 | 0.57 |  |  |  |
| Diabetes (yes=1) | 0.09 | -0.03-0.21 | 0.01 | 0.13 | - |  |  |
| HF aetiology (ischemic=1) | 0.17 | 0.06-0.28 | 0.05 | 0.003 | **0.06** | **0.02-0.11** | **0.006** |
| Betablockers (any=1) | -0.26 | -0.40 to -0.12 | 0.07 | 0.0004 | - |  |  |
| RAS inhibitors (any=1) | -0.10 | -0.23-0.03 | 0.01 | 0.12 | - |  |  |
| SGLT2i (any=1) | 0.05 | -0.11-0.20 | 0.002 | 0.55 |  |  |  |
| TSAT, % | -0.12 | -0.17 to -0.07 | 0.12 | <0.0001 | - |  |  |
| Soluble transferrin receptor, mg.L^-1^ | 0.12 | 0.07-0.17 | 0.12 | <0.0001 | **0.06** | **0.02-0.10** | **0.009** |
| Log-transformed CRP, mg.L^-1^ | 0.14 | 0.08-0.19 | 0.14 | <0.0001 | **0.07** | **0.02-0.11** | **0.006** |
| Log-transformed NT-proBNP, ng.L^-1^ | 0.12 | 0.06-0.17 | 0.11 | <0.0001 | - |  |  |
| Albumin, g.L^-1^ | -0.07 | -0.12 to -0.01 | 0.04 | 0.01 | - |  |  |
| MELD-XI score | 0.10 | 0.05-0.15 | 0.08 | 0.0002 | **-** |  |  |
| eGFR CKD EPI, ml.min^-1^.1.73 m^-2^ | -0.04 | -0.09-0.01 | 0.01 | 0.15 |  |  |  |
| Haemoglobin, g.L^-1^ | -0.05 | -0.10-0.01 | 0.02 | 0.08 | - |  |  |
| Neutrophil to lymphocyte ratio | 0.08 | 0.02-0.13 | 0.05 | 0.005 | **0.05** | **0.01-0.10** | **0.02** |
| BMI: body mass index; COPD: chronic obstructive pulmonary disease; CRP: C-reactive protein; ECG: electrocardiogram; eGFR: estimated glomerular filtration; HF: heart failure; LV EF: left ventricular ejection fraction; MELD-XI: model for end-stage liver disease excluding international normalized ratio; NLR: neutrophil to lymphocyte ratio; PAWP: pulmonary artery wedge pressure; RAP: right atrial pressure; RAS: renin-angiotensin system; SGLT2i: sodium-glucose cotransporter 2 inhibitor; TSAT: transferrin saturation. | | | | | | | |

**Supplementary Table 7 Multivariable Cox proportional hazards regression analysis**

| **Variable** | **Model 2*** | | |
| --- | --- | --- | --- |
|  | **aHR per 1 SD change** | **95%CI** | **p** |
| LD, HU | 1.39 | 1.06-1.79 | 0.013 |
| GGO, g | 1.33 | 1.05-1.62 | 0.011 |
| HAA, g | 1.27 | 0.97-1.62 | 0.065 |
| PAWP, mmHg | - | - | - |
|  | **Model 3**** | | |
| LD, HU | 1.19 | 0.74-1.95 | 0.49 |
| GGO, g | 1.12 | 0.71-1.68 | 0.59 |
| HAA, g | 0.74 | 0.40-1.34 | 0.33 |
| PAWP, mmHg | 0.91 | 0.72-1.15 | 0.42 |
|  | **Model 4***** | | |
| LD, HU | 1.33 | 1.04-1.69 | 0.020 |
| GGO, g | 1.28 | 1.03-1.55 | 0.016 |
| HAA, g | 1.22 | 0.96-1.53 | 0.10 |
| PAWP, mmHg | 1.04 | 0.83-1.29 | 0.76 |
| *Adjusted for age, sex, log-transformed NT-proBNP, LV EF, aetiology of HF and PAWP  ** Adjusted for age, sex, log-transformed NT-proBNP, LV EF, aetiology of HF, GGO and LD  *** Adjusted for age, sex, log-transformed NT-proBNP, LV EF, aetiology of HF, COPD/asthma and diabetes aHR: adjusted hazard ratio; COPD: chronic obstructive pulmonary disease; GGO: ground glass opacities; HAA high attenuation areas; LD lung density; PAWP: pulmonary artery wedge pressure | | | |

**Supplementary figures**

c
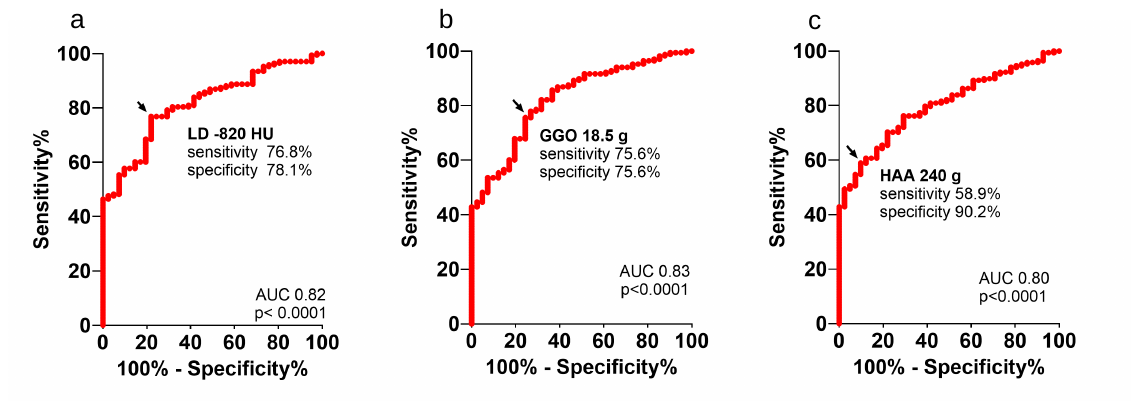

b

a

c

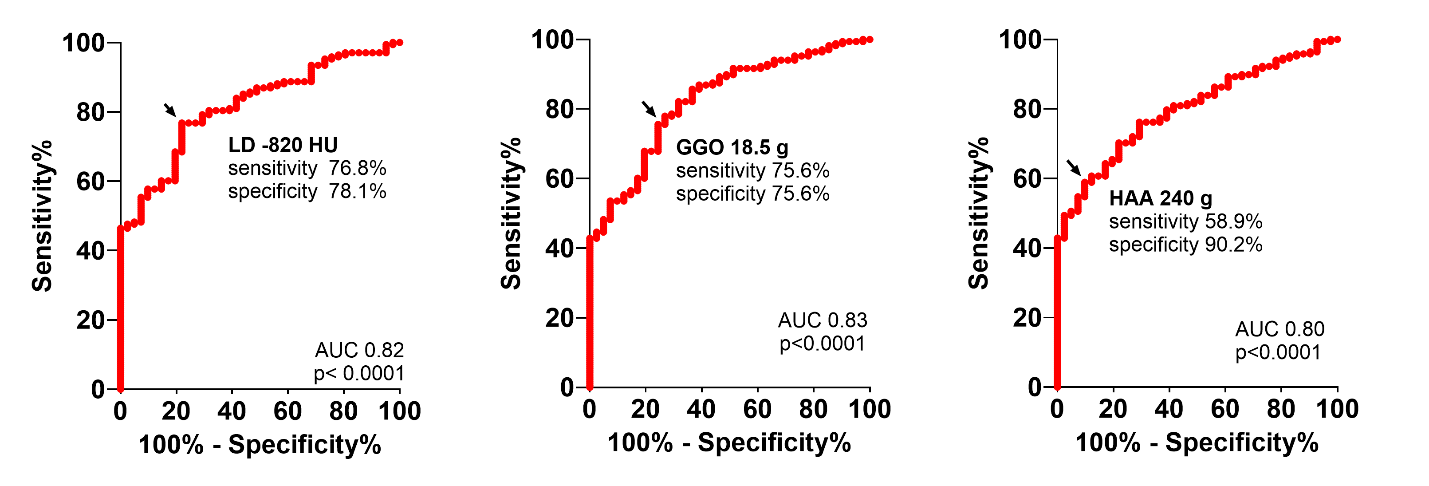

**Suppl. Figure 1** ROC curve distinguishing patients with HF from controls based on a) mean lung density; b) ground glass opacities; c) high attenuation areas

Abbreviations: HF: heart failure; ROC: receiver operating characteristic

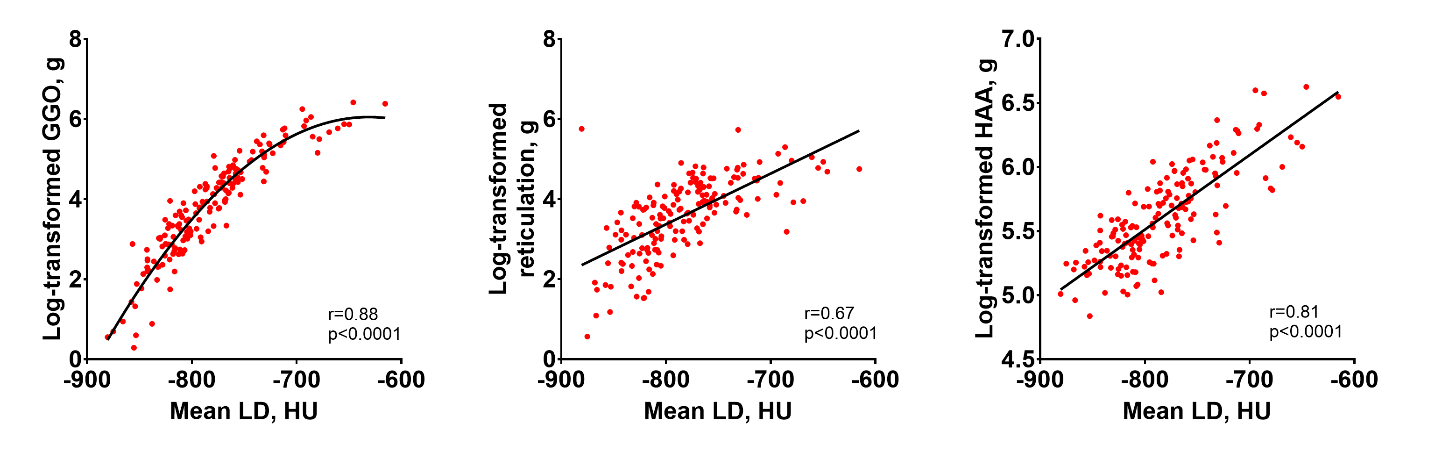

c

b

a

**Suppl. Figure 2** Association between mean lung density and a) log-transformed GGO; b) log-transformed reticulation; c) log-transformed HAA

Abbreviations: GGO: ground glass opacities; HAA high attenuation areas; HU Hounsfield units; LD: lung density

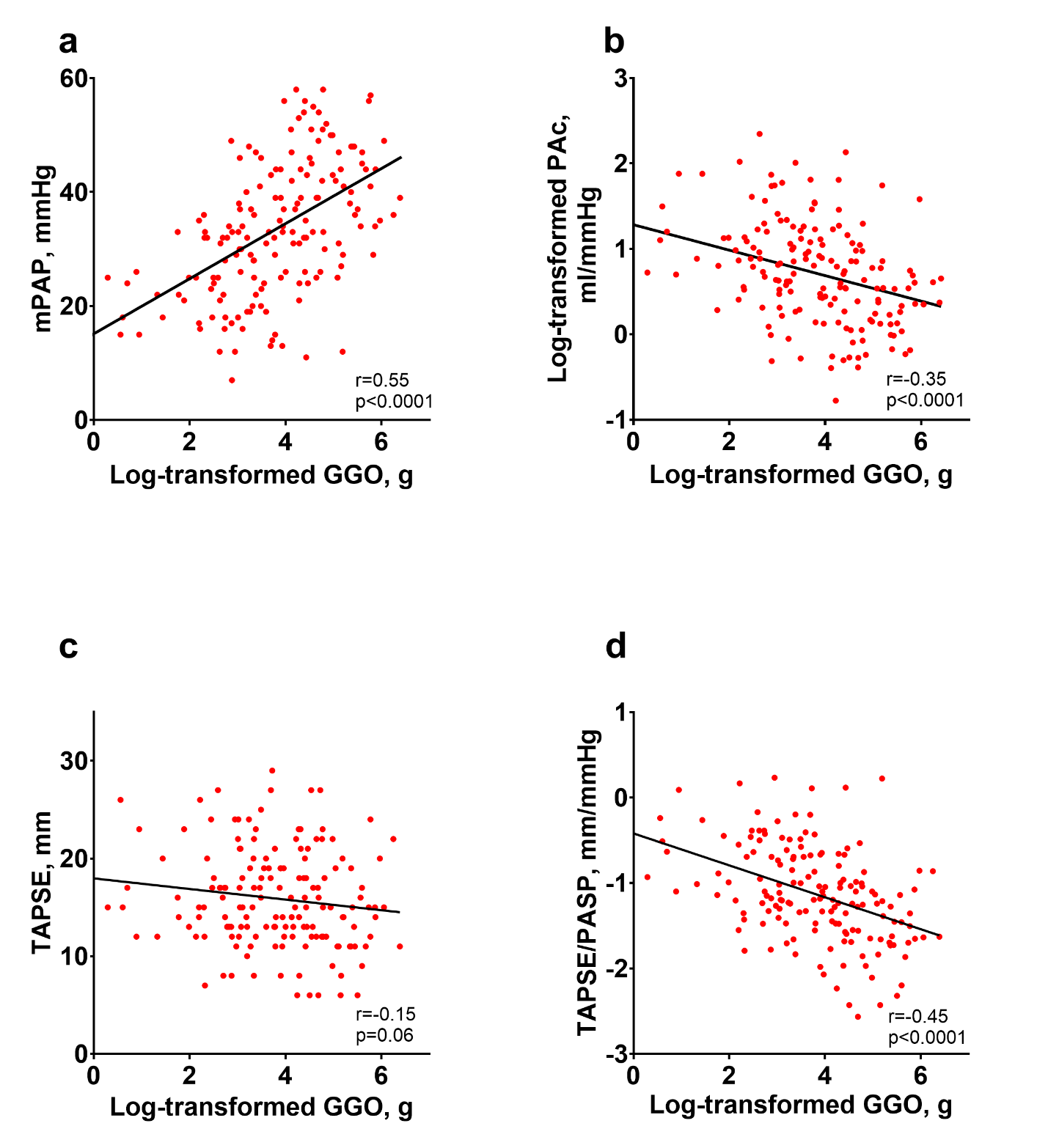

**Suppl. Figure 3** Association between log-transformed ground glass opacities and a) mean PA pressure; b) PA compliance; c) RV function by TAPSE; d) right ventricle/PA coupling

Abbreviations: PA: pulmonary artery; RV: right ventricular; TAPSE: tricuspid annular plane systolic excursion

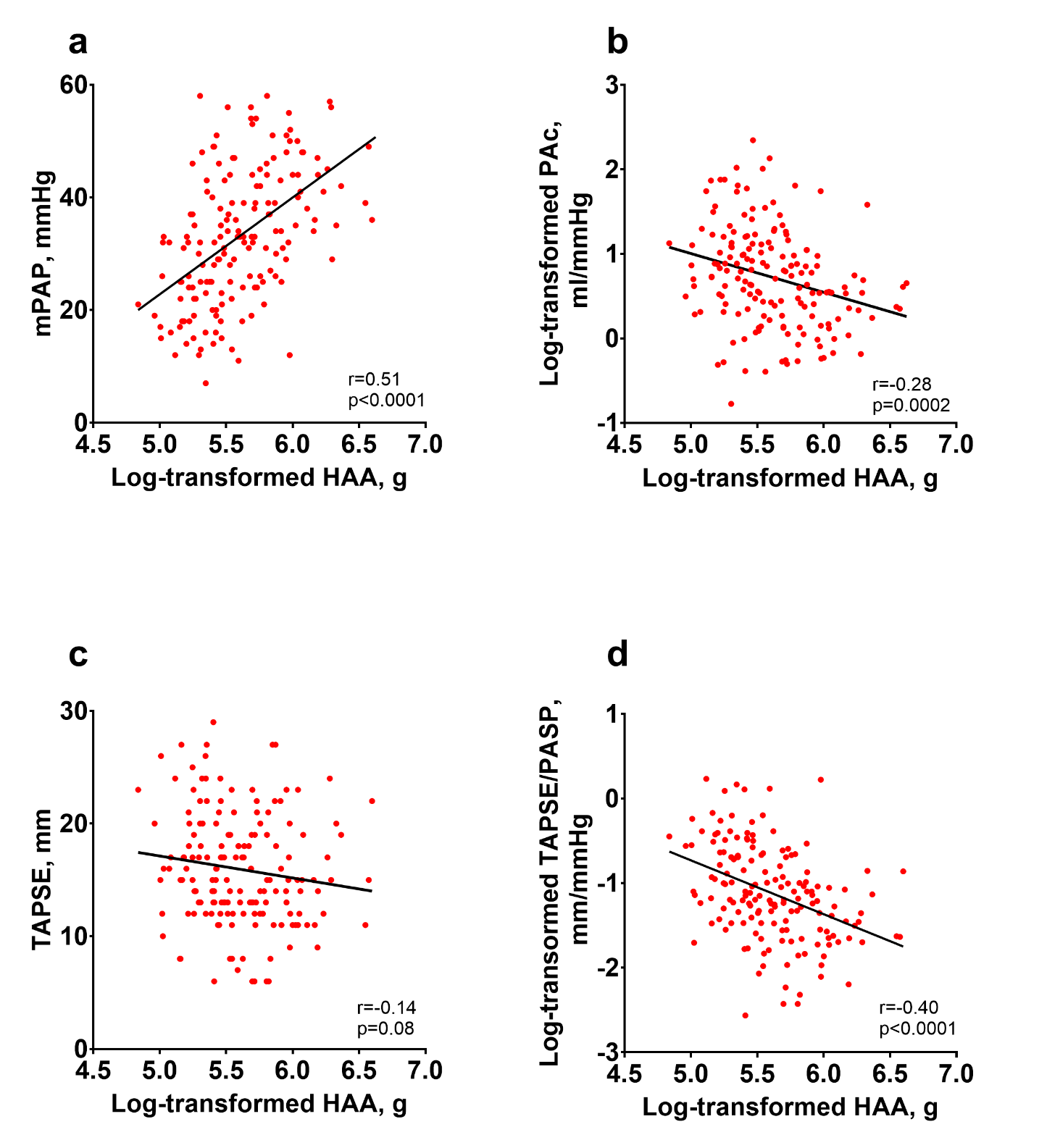

**Suppl. Figure 4** Association between log-transformed high attenuation areas and a) mean PA pressure; b) PA compliance; c) RV function by TAPSE; d) right ventricle/PA coupling

Abbreviations: PA: pulmonary artery; RV: right ventricular; TAPSE: tricuspid annular plane systolic excursion
